# Childhood Poverty and Epigenetic Aging in Fourteen Clocks: A Multiverse Analysis of the Future of Families and Child Wellbeing Study

**DOI:** 10.64898/2026.12.03.26369597

**Authors:** Jamie L Hanson

**Affiliations:** Department of Pediatrics, Medical College of Wisconsin; Milwaukee, WI 53226

**Keywords:** childhood poverty, epigenetic aging, DNA methylation, multiverse analysis, specification curve

## Abstract

Childhood poverty has been linked to accelerated epigenetic aging, but findings are inconsistent, and studies differ in clock, poverty measure, covariates, and technical adjustments. We ran a multiverse analysis in the Future of Families and Child Wellbeing Study, a U.S. birth cohort with saliva DNA methylation for 2,039 children at age 9, age 15, or both. We crossed 14 clock scores with 9 measures of income-to-needs and material hardship from birth to age 9, 2 ages, 3 covariate sets, 3 cell-composition adjustments, 4 approaches to array and batch, and the presence or absence of adjustment for childhood adversity, giving 18,144 specifications, each tested against a permutation null. Greater poverty was associated with a faster pace of aging (median β = 0.051 SD per SD of poverty; 50.4% of specifications significant, all positive; permutation P = .002) and with older second-generation clock estimates (median β = 0.022; 24.9% significantly positive; P = .002). First-generation clocks showed the reverse (median β = −0.027; 29.6% significantly negative; P = .002), and the pediatric clock was unrelated to poverty (P = .60). Clock choice explained 77% of the variance in estimates. Income-to-needs measures replicated more often than material hardship (62.3% vs. 8.9% of pace-of-aging specifications significant), and adjustment for race and ethnicity was the next largest source of variability. Effects were small: each SD of poverty corresponded to about 0.8% faster aging on DunedinPACE. The choice of clock determines whether childhood poverty appears to accelerate epigenetic aging, and in which direction.

**Significance Statement:** Children who grow up in poverty are thought to age faster biologically, and epigenetic clocks are a common way to test this. Published studies use different clocks, poverty measures, and statistical adjustments, and their results disagree. We fit every combination of these choices, 18,144 models, in a large U.S. birth cohort. Poverty was linked to faster aging on pace-of-aging clocks and on clocks trained on mortality risk, to slower aging on clocks trained on chronological age, and not at all on a pediatric clock. The clock a study uses mattered far more than any other choice, and effects were small. Studies of poverty and biological aging should report results across clocks rather than for one.

## Introduction

Childhood poverty is common and its effects on health and development persist for decades [1]. One emerging pathway that might connect early disadvantage to chronic disease and higher mortality is accelerated biological aging [2, 3]. Biological age has been estimated from telomere length, brain imaging, and other measures, and people who appear older on these measures tend to have poorer health [4, 5]. Among these, epigenetic age is estimated by combining DNA methylation values at selected sites across the genome [6]. Earlier studies established that it predicted multimorbidity, cardiovascular disease, and all-cause mortality [7, 8]. These findings made epigenetic age a candidate marker of the biological cost of economic disadvantage that could be present years before negative outcomes emerge.

Evidence supports this idea across samples and developmental periods. Children raised in lower socioeconomic conditions show faster epigenetic aging [9, 10]. Such patterns appeared for family-level and neighborhood-level disadvantage and across repeated waves in the same children and adolescents [3, 11]. Studies of adults report similar associations, with childhood poverty correlating with older epigenetic age in midlife and later life [12]. However, findings are not perfectly uniform. In two UK cohorts, childhood socioeconomic status (SES) was unrelated to epigenetic age in adulthood [13]. Reports have similarly not found main effects of SES on advanced epigenetic age, and significant associations were only seen for SES in the context of other variables or in subgroups [14, 15]. Finally, in some work deriving profiles of neighborhood risk, children born into neighborhoods with high levels of socioeconomic deprivation did not differ in first-generation epigenetic age trajectories from childhood to adolescence [16].

These inconsistencies could be due to conceptual or methodological elements of different studies. Conceptually, how economic disadvantage is modeled and when it is examined during development could be contributing to inconsistent findings [17]. Methodologically, differences in study design and analytic choice could produce differing results. In the space of epigenetics, researchers often examine multiple epigenetic clocks [18] and effects may vary by the specific “generation” of epigenetic clocks. Meta-analyses found near-zero associations between SES and clocks trained to predict chronological age, such as Horvath and Hannum, but larger and more consistent associations with clocks trained on morbidity, mortality, or pace of aging, such as PhenoAge, GrimAge, and DunedinPACE [19]. All told, there are a host of conceptual and methodological decisions (when exposure is measured, how age acceleration is defined, whether to adjust for cell composition, which covariates to include) that remain unexamined, and no study has tested how these choices combine to shape results.

To deal with variability in analytic choices, researchers are increasingly turning to “multiverse analysis”, in which every reasonable combination of analytic choices is run to map how sensitive conclusions are to those choices [20]. In social science research, results can vary substantially depending on how key variables are operationalized and which covariates are included [20]. However, multiverse analysis has rarely been applied to childhood poverty and epigenetic aging.

Here, we took a multiverse approach to examine relations between epigenetic aging and economic disadvantage. Using the Future of Families and Child Wellbeing Study, we examined multiple generations of epigenetic clocks, from those trained on chronological age [21, 22] to those trained on mortality risk [8, 23], and the pace of aging [24]. Beyond clock choice, we also included decisions on whether to adjust for estimated cell-type proportions, and the inclusion or exclusion of different covariates (e.g., sex, race and ethnicity, prenatal tobacco exposure) in our multiverse. We hypothesized that greater economic disadvantage would be associated with accelerated epigenetic aging. We anticipated that these associations would hold across the majority of specifications, and would be strongest for second- and third-generation clocks. In a secondary analysis, we explored whether the operationalization of disadvantage (income versus self-reported hardship) led to variations in results. By mapping this full set of analytic paths, we hope to clarify past discrepancies and identify the most stable relations between early economic marginalization and epigenetic aging.

## Materials and Methods

### Participants

This study analyzed data from the Future of Families and Child Wellbeing Study (FFCWS; formerly the Fragile Families and Child Wellbeing Study), a population-based birth cohort of 4,898 children born between 1998 and 2000 in 20 large U.S. cities, with an oversample of births to unmarried parents [25]. Families were interviewed at the child’s birth and again when children were approximately 1, 3, 5, 9 and 15 years old. The cohort is economically and racially diverse, and many families experienced poverty in early childhood.

Saliva DNA methylation (DNAm) data were available for 2,039 children at age 9, age 15, or both [26, 27]: 1,971 at age 9, 1,974 at age 15, and 1,906 at both. All 2,039 were included in the analytic sample; sample sizes varied by specification (see Analysis Plan). Supplementary Table S1 presents sample characteristics. We used the public-use FFCWS data (ICPSR 31622) distributed by the Inter-university Consortium for Political and Social Research [28].

### DNA Methylation and Epigenetic Clocks

Saliva was collected at the age 9 and age 15 home visits and assayed on the Illumina 450K (874 children) or EPIC (1,165 children) array, with each child’s two samples run on the same array. Samples were processed in 48 batches. The FFCWS biomarker team handled quality control and preprocessing (Supplementary Methods).

The FFCWS team calculated the clocks with published algorithms. We analyzed all 14 clock scores in the public-use release, grouped into four families by how they were developed. First-generation clocks were trained to predict chronological age: the Horvath pan-tissue clock [22], the Hannum clock [21], the skin-and-blood clock [29], and a weighted Hannum estimate that combines the Hannum clock with the estimated abundance of three age-related immune cell types [30]. Second-generation clocks were trained on phenotypic markers of aging and mortality risk: PhenoAge [23] and GrimAge [8]. Pace-of-aging clocks estimate the rate of biological aging from longitudinal decline across organ systems: DunedinPoAm [31] and DunedinPACE [24].

The pediatric PedBE clock was developed in children’s buccal epithelial cells [32]. For five clocks (Horvath, skin-and-blood, Hannum, PhenoAge, and GrimAge), we also analyzed principal-component (PC) versions, built from principal components of many CpG sites to reduce noise and improve reliability [33].

Raw clock values differed substantially between arrays, partly because EPIC arrays lack some CpG sites used by each clock, so we standardized (z-scored) each clock within each combination of age (9, 15) and array (450K, EPIC). Every model included chronological age at sample collection, so each estimate reflects an association with epigenetic age acceleration (the part of the clock not explained by age) rather than with epigenetic age itself. On every clock, higher values indicate older or faster epigenetic aging.

### Poverty Exposure

Our primary exposure was family poverty from birth to age 9, measured with the FFCWS household income-to-needs ratio (household income divided by the federal poverty threshold for the family’s size) at birth and at ages 1, 3, 5 and 9. We operationalized poverty seven ways, varying threshold, timing and duration: (1) the income-to-needs ratio at birth (continuous); (2) being below the poverty line at birth (ratio < 1.0); (3) being in deep poverty at birth (ratio < 0.5);

(4) the mean ratio from birth to age 9; (5) the share of waves from birth to age 9 spent below the poverty line; (6) the mean ratio from birth to age 3; and (7) the mean ratio at ages 5 and 9. Continuous ratios were log-transformed and reverse-scored (−log of the ratio, floored at 0.05) so that higher values indicated greater poverty.

Two material hardship measures captured economic strain that income typically misses [34]. At ages 1, 3, 5 and 9, mothers reported past-year hardships such as food insecurity, unpaid rent or utility bills, utility shut-offs, eviction, or being unable to afford medical care (8 to 12 yes/no items per wave). We used the share of items endorsed at age 9 and the mean share across ages 1 to 9. These nine measures (seven poverty, two hardship) formed the exposure decision point in the primary multiverse. Supplementary Table S3 lists the variables, waves and decision rules for every measure.

### Childhood Adversity

Childhood adversity was an optional covariate in the primary analysis. Following the adverse childhood experiences (ACE) framework [35], we coded eight categories of adversity between birth and age 9 from mother and primary-caregiver reports that included abuse, violence exposure, and other adversity. The ACE share was the proportion of eight categories a child experienced, computed for children with at least six categories observed. Supplementary Tables S3 and S4 detail the specific items and at what age these measures were collected.

### Decision Points and Covariates

Following a multiverse approach [20] and our prior work [36], we identified the analytic decisions on which published studies of early adversity and epigenetic aging most often differ, then crossed every reasonable option at each. The multiverse had six decision points shared by both analyses and a seventh that differed between them.

The first decision point was the epigenetic clock (all 14, because clocks from different generations capture different aspects of aging; results are summarized within each family and for each clock). The second was age at DNAm measurement (9 or 15 years), with models fit separately at each age. The third was the nine poverty and hardship measures above. The fourth was the sociodemographic covariate set. We used three nested sets: (a) child sex only; (b) child sex and maternal race and ethnicity; and (c) child sex, maternal race and ethnicity, and perinatal factors (maternal age at birth, any smoking during pregnancy, and low birth weight). The fifth was adjustment for cell-type composition, because saliva contains a variable mix of epithelial and immune cells whose DNAm differs. We compared (a) no adjustment, (b) adjustment for the epithelial cell proportion estimated with a saliva-specific reference panel developed in children [37], and (c) adjustment for epithelial and fibroblast proportions estimated with EpiDISH [38], with immune cells as the reference category. Both sets of estimates are distributed with the FFCWS data. The sixth was handling of technical variation from array type and processing batch. We compared four approaches: (a) pooling both arrays with an array indicator; (b) pooling with batch indicators (each batch ran on a single array); (c) 450K children only; and (d) EPIC children only. The seventh was adjustment for childhood adversity, which is correlated with poverty but often studied separately.

### Analysis Plan

For each specification, we fit an ordinary least-squares regression of the standardized clock on the exposure, chronological age, and the covariates and adjustments that specification called for. Exposures were standardized within each age in the DNAm sample, so β is the difference in the clock, in standard deviations, per standard-deviation difference in exposure. All exposures were scored so that higher values indicated greater disadvantage. Each specification used complete cases for its own variables (primary analysis: N = 737 to 1,974, median 1,447; secondary analysis: N = 732 to 1,969, median 1,438).

The primary analysis crossed 14 clocks × 2 ages × 9 exposure operationalizations × 3 covariate sets × 3 cell-composition adjustments × 4 array/batch approaches × 2 adversity adjustments, yielding 18,144 unique specifications (Figure 1). Specifications were ranked by estimated effect and displayed as specification curves [39], separately for each clock family and each clock.

**Figure 1.**
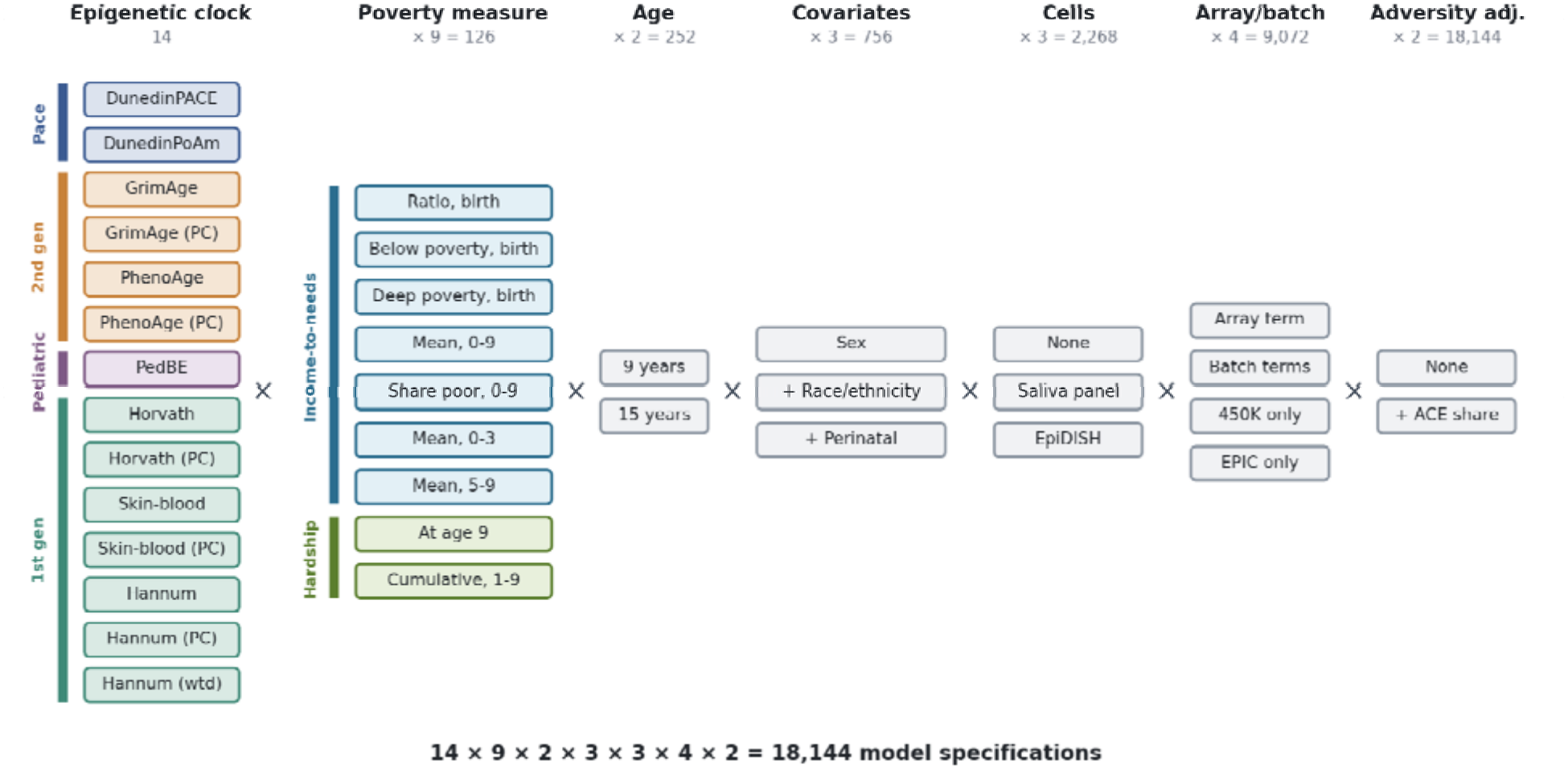
Multiverse Forking Paths. Seven decision points and their options; each option is crossed with all options at the other decision points. Counts beneath each heading are cumulative. Clocks are grouped by family and poverty measures by construct. Total: 14 × 9 × 2 × 3 × 3 × 4 × 2 = 18,144 model specifications. Alt text: Diagram of the seven analytic decision points (epigenetic clock, poverty measure, age, covariate set, cell-composition adjustment, array or batch handling, and adversity adjustment), each listing its options, with cumulative counts reaching 18,144 model specifications.

For each set of specifications (for example, all pace-of-aging models, or all DunedinPACE models with the adversity adjustment), we summarized the median β and the proportions of specifications with statistically significant (p < .05) positive and negative associations. To test whether these summaries exceeded chance, we used a permutation approach following specification curve inference [39]. Within each age, we randomly shuffled the full set of exposure measures across children, leaving each child’s clock, covariates, and adjustment variables intact, and re-estimated all specifications; repeating this 500 times (random seed 20260928) produced a null distribution for each summary. The permutation p-value was (1 + the number of permutations at least as extreme as the observed value) / 501, so the smallest attainable p-value was .002. We ran these tests for each clock family and each clock, overall and separately by age, exposure construct, specific exposure, and adjustment level. To identify which decisions drove the results, we decomposed variance in β into the share explained by each decision point (η^2^ from a linear model of β on all decision points). Analyses were conducted in R (version 4.6.1) using data.table (1.18.6.1) and ggplot2 (4.0.3).

### Ethics

The original FFCWS data collection was approved by the institutional review boards at Princeton University and the University of Michigan; parents or guardians gave written informed consent, and youths gave assent. This secondary analysis used only de-identified public-use data and was determined to be not human subjects research by the University of Pittsburgh.

### Use of AI tools

Claude (Anthropic), using the Claude Opus 5.5 model, was used as a coding assistant to write and revise R and Python code for the figures, tables, and supplementary material, and to edit manuscript text for typographical and grammatical errors. The author specified each analysis and figure, reviewed and ran all code, checked all reported values against the analysis output, and takes full responsibility for the content.

## Results

## Main Results

Of the 4,898 children in FFCWS, 2,039 had saliva DNA methylation (Supplementary Table S1). Crossing every analytic choice produced 18,144 specifications, with complete-case samples of 737 to 1,974 children (median, 1,447). A STROBE flow diagram of participant data loss is in Supplementary Fig. S1.

Across these specifications, greater poverty from birth to age 9 was associated with a faster pace of aging and older second-generation epigenetic aging clock estimates, but with younger first-generation estimates (Figures 2-3; Supplementary Table S2). For pace-of-aging clocks, 2,432 of 2,592 point estimates were positive, and 1,307 (50.4%) were significant at P < .05, all in the positive direction (median β, 0.051 SD per SD of poverty; permutation P = .002). For second-generation clocks, 1,290 of 5,184 specifications (24.9%) were significantly positive and 1 was significantly negative (median β, 0.022; P = .002). First-generation clocks showed the opposite relation, with median β, −0.027; P = .002. Approximately 29.6% (2,687 of 9,072) were significantly negative and <1% were significantly positive. The pediatric clock was mostly unrelated to poverty, with 22 of 1,296 specifications (1.7%) significant (median β, −0.004; P = .60).

**Figure 2.**
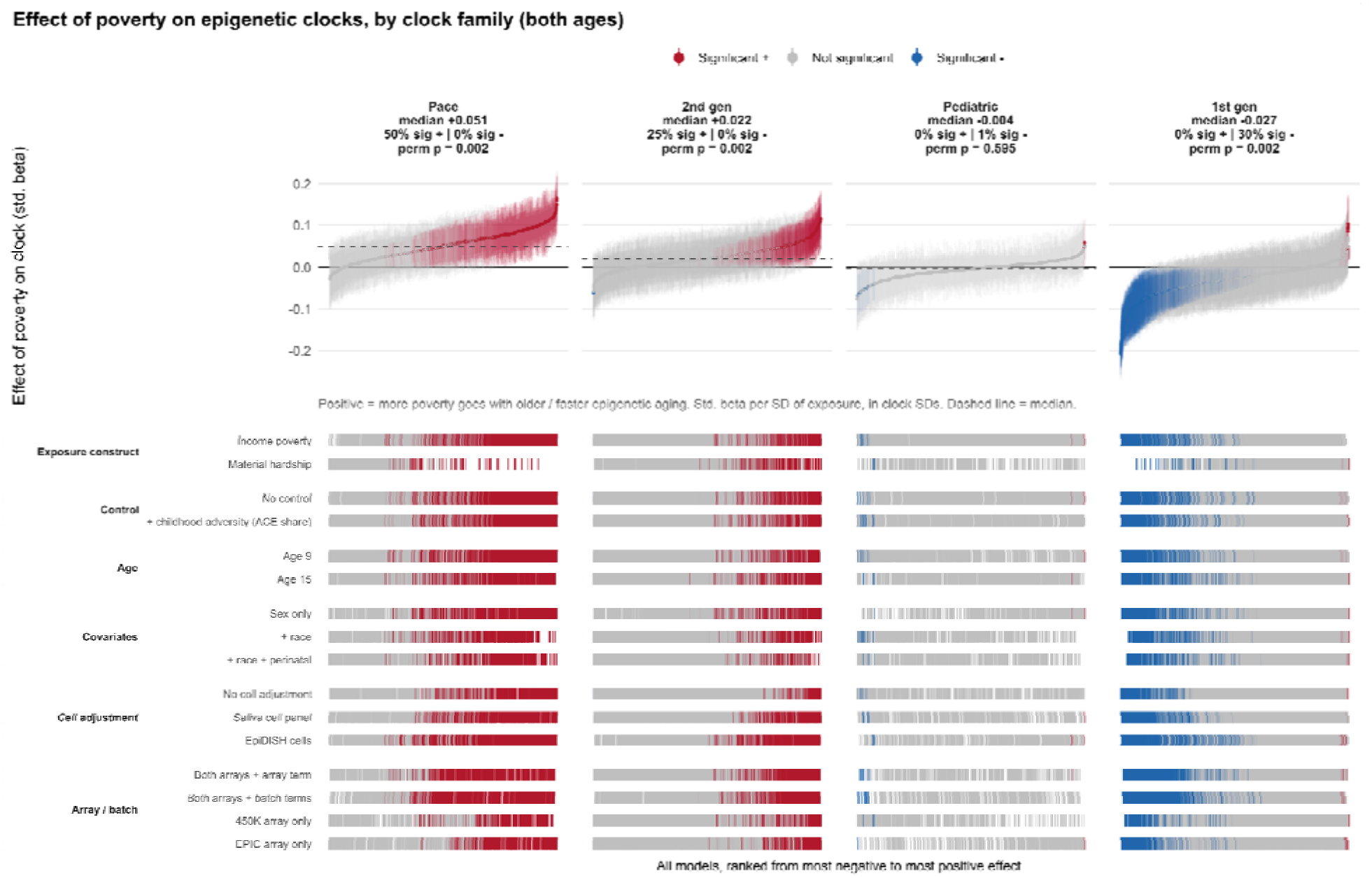
Top, each specification’s estimate (standardized β, SD of clock per SD of poverty) with its 95% CI, ranked from most negative to most positive; estimates are marked as significantly positive, significantly negative (P < .05), or not significant; the dashed line marks the median. Positive values indicate that more poverty goes with older or faster epigenetic aging. Column headers give the median β, the percentage of specifications significant in each direction, and the permutation P for the median (500 permutations). Bottom, the analytic choices behind each specification: exposure construct, adversity control, age at DNA methylation, covariate set, cell-composition adjustment, and array or batch handling. Alt text: Specification curves for four clock families. Upper panels plot each specification’s estimate with its 95% confidence interval, sorted from lowest to highest; lower panels mark the analytic choices behind each estimate. Pace-of-aging and second-generation estimates lie mostly above zero, first-generation estimates mostly below zero, and pediatric estimates near zero.

**Figure 3.**
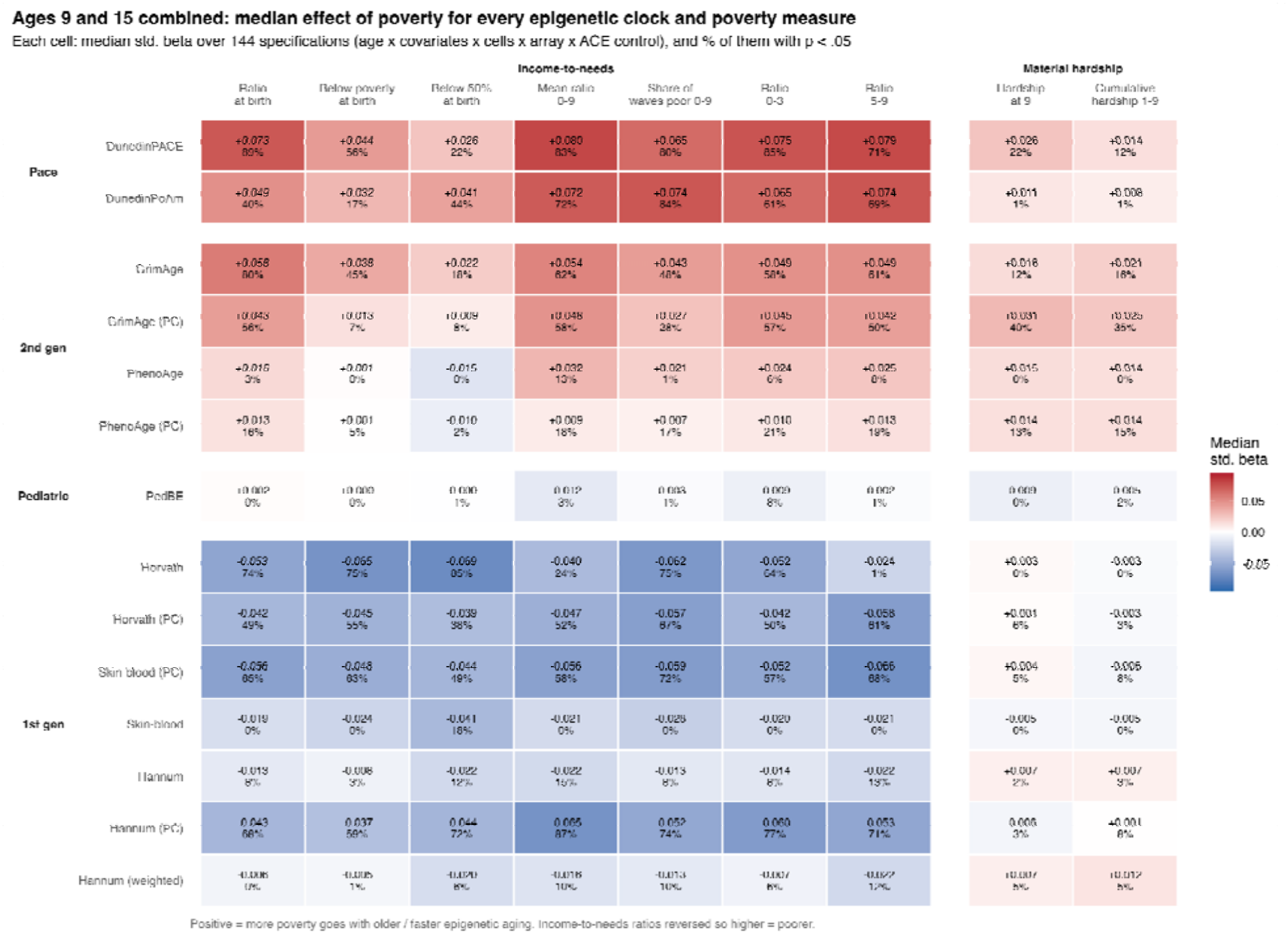
Each cell gives the median standardized β over 144 specifications (2 ages × 3 covariate sets × 3 cell-composition adjustments × 4 array or batch options × 2 adversity adjustments) and the percentage of those specifications with P < .05. Positive values indicate that more poverty goes with older or faster epigenetic aging; negative values, the reverse. Income-to-needs ratios were reversed so that higher values indicate greater poverty. Alt text: Heatmap with the 14 epigenetic clocks as rows and the 9 poverty and hardship measures as columns; each cell gives the median estimate and the percentage of significant specifications for that clock and measure.

Overall, associations were small. DunedinPACE was significant in 57.6% of its 1,296 specifications (median β, 0.057; P = .002). Each SD of poverty corresponded to about 0.01 additional years of biological aging per calendar year, or 0.8% faster aging. Some comparisons were larger: with poverty averaged across waves from birth to age 9, the DunedinPACE median was 0.080.

## Drivers of Effects Across Specifications

Epigenetic clock choice drove most of the variation. With the poverty measure held fixed (mean ratio from birth to 9), the clock explained 77% of the variance in β, and its interaction with covariate set another 11% (Figure 4). Associations with income were mostly robust, but connections with material hardship were not. For pace-of-aging clocks, income-to-needs measures were significant in 62.3% of specifications and hardship measures in 8.9% (Figure 4).

**Figure 4.**
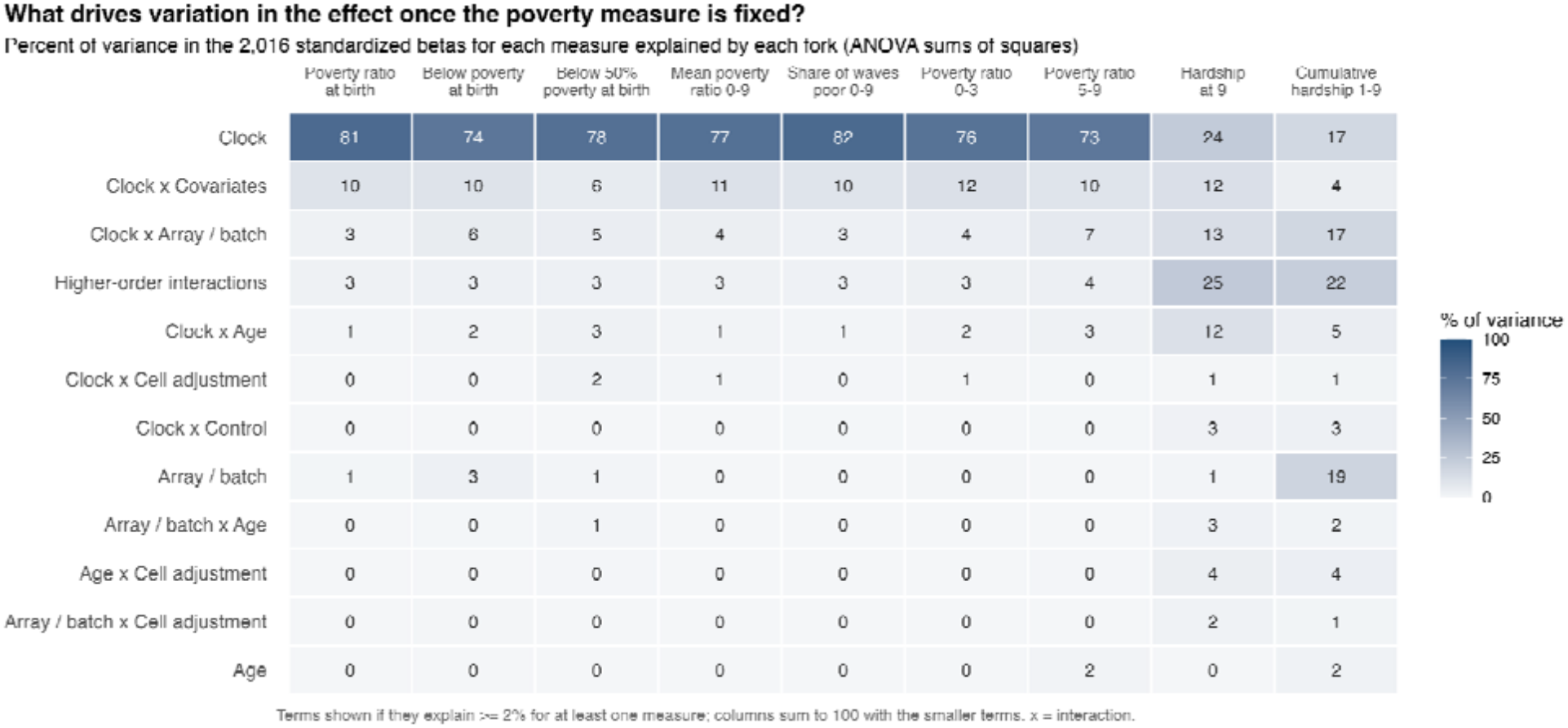
Sources of Variation in the Estimated Effect of Poverty, With the Poverty Measure Held Fixed. For each poverty measure, the percentage of variance in the 2,016 standardized β values explained by each analytic choice and their 2-way interactions (analysis of variance sums of squares). Terms explaining at least 2% for at least 1 measure are shown; columns sum to 100% with the smaller terms. Alt text: Bar chart showing, for each poverty measure, the percentage of variance in the estimates explained by each analytic choice and their two-way interactions; the clock accounts for the largest share.

Examining covariates, race and ethnicity consistently influenced which relations were significant, but associations were less impacted when cell-composition or childhood adversity was adjusted for. Adding race and ethnicity lowered the share of significant pace specifications from 69.0% with sex alone to 44.1%, and the pace median from 0.068 to 0.046; across matched specifications, the median shrinkage was 39%. In contrast, cell-composition adjustment did not meaningfully move the median (0.051 without vs 0.053 with EpiDISH estimates) but raised the share of significant pace specifications from 43.8% to 59.3%. Similarly, inclusion of childhood adversity in models left estimates mostly unchanged for pace-of-aging and first-generation clocks. Adversity did, however, reduce the median estimate for second-generation epigenetic aging clocks by over a third (0.027 to 0.017). This pattern indicates that, after the clock itself, race adjustment was the main source of specification-dependent variability.

## Sensitivity Analyses

The family-level results remained mostly consistent across different subsamples of participants (Supplementary Table S2). Estimates were similar at age 9 and age 15 (pace, 0.058 vs 0.048; r = .88 across 9,072 matched specifications) and in a fixed sample of the same 1,684 children (0.049, 0.023 and −0.029). As noted in greater detail in our supplement, the pattern was the same in girls and boys, and no clock or family differed by sex after correction for multiple comparisons. No family results changed with 3 permutation seeds, and a Freedman–Lane residual permutation, or heteroskedasticity-robust SEs.

## Discussion

Across 18,144 analytic specifications in the Future of Families and Child Wellbeing Study, we found that epigenetic age clocks and operationalizations of poverty impacted the consistency of connections between poverty and advanced epigenetic age. Pace-of-aging clocks were most consistently related to poverty, with 22-89% of models being significant. Second-generation clocks and first-generation clocks were less consistent, with 0-87% of models being significant. Notably, Pace-of-aging and second-generation clocks displayed positive relations with poverty, while first-generation clocks, in contrast to our predictions, showed negative associations with poverty. Operationalization of poverty and lower socioeconomic status greatly influenced results with income-to-needs being most consistently related to differences in epigenetic age, while material hardship was more variably connected to this accelerated biological age. In terms of specific covariate adjustment, race and ethnicity had the largest impact, often reducing associations between epigenetic age and poverty by a third. Inclusion of childhood adversity did not significantly impact associations for pace-of-aging and first-generation clocks, but lower associations for second-generation clocks by about 37%. Epigenetic ages derived from the pediatric PedBE clock were rarely significant (0-8%) associated with poverty exposure. Technical corrections (e.g., cell-composition; batch array) did not consistently reduce significant relations across the different clocks.

Our results broadly fit with past publications, especially variability in associations depending on clock type. Recent meta-analytic work by [19] found near-zero associations between SES and clocks trained to predict chronological age, but larger and more consistent associations with clocks trained on morbidity, mortality, or pace of aging. In slight contrast, we actually find negative associations between first-generation clocks and exposure to poverty. Related to race, epigenetic age, and poverty, the changes in estimates that we found connect with past epigenetic age work centralizing race and discrimination [27, 40]. For example, Assari and Zare [40] found race and ethnicity was related to accelerated epigenetic age and this was partially mediated by exposure to poverty. These results connect to the larger, unsettled question about how to deal with race and ethnicity in biologically-focused work [41]. Race and ethnicity are correlated with income, but given that poverty and systemic racism are intertwined, also mark exposure to disadvantages that income alone does not capture. It may be possible to use other markers of social determinants of health as covariates, but simply replacing race and ethnicity with alternative covariates may induce bias [42]. It is, therefore, likely best to present adjusted and unadjusted models side by side for this reason.

In thinking about results in regards to socioeconomic status, income-to-needs was more consistently related to epigenetic age than hardship. It is also notable that average income measures were more connected to epigenetic age than a single income-to-needs measure or binary poverty level cutoff. This is in slight contrast to connections between SES measures and psychopathology. Recent meta-analytic work has found stronger associations for experienced deprivation and hardship, like receipt of public assistance, compared to income measures [43]. Hardship measures may be measuring episodic, potentially less persistent, challenges and there is more variability across time [44]. Income poverty, by contrast, tends to persist, and persistent poverty is more consequential for children than transient poverty [45] consistent with the idea that cumulative exposure becomes embedded in biology [46]. Wealth may be more persistent still: net worth poverty is more common than income poverty among U.S. children and predicts poorer child well-being, so epigenetic aging may relate even more closely to family wealth than to income [47].

Examining effects, it was slightly surprising that first-generation epigenetic clocks showed poverty exposure was related to slower aging. We do not think this is an example of “skin deep resilience”, or the idea that low-socioeconomic-status youth may maintain high self-control but this comes at the cost of poorer physical health [48]. Income-to-needs and material hardship were both related to behavioral problems in the same sample (as noted in our supplement).

Relations between all the epigenetic clocks and poverty were modest, so we believe the inverse relations seen for first-generation clocks need replication before moving forward any deep interpretation. Even for the pace-of-aging clocks that had consistent connections to poverty, each standard deviation of poverty corresponded to 0.8% faster aging. Whether these modest differences accumulate into differences in health across the life course is a question for longer follow-up of this and other cohorts.

While we believe our work is rigorous and transparent, it is not without limitation. First and foremost, the design is observational, and unmeasured family characteristics could be amplifying or attenuating effects. We did not use survey weights and only analyzed complete cases for each specification. Second, epigenetic aging was measured via saliva, but most of the epigenetic clocks were trained, often, with blood samples; only PedBE was developed in buccal cells, and the Horvath clocks across many tissues. Saliva contains a mix of epithelial and immune cells, which is why we treated cell-composition adjustment as a decision point. Clocks may, however, still behave differently in saliva than in the tissue they were trained on. Third, we found no evidence that associations differed by sex, but with about 1,000 children per sex the study could detect only differences roughly as large as the overall association. Finally, prenatal smoking was the only prenatal exposure we modeled. Future models could include a more extensive panel of prenatal confounds.

Thinking holistically, we believe this is a strong application of the multiverse to questions of developmental science [49]. Many effects of accelerated epigenetic or biological aging may depend heavily on methodology. We think this is an important conclusion, likely with implications for emerging research on “brain age” and other biological ages [50]. Showing the derivation of biological age from multiple algorithms and finding similar patterns across them will be critical for the field to make progress on social epidemiological questions and understanding how the social environment may (or may not) become biologically embedded. Moving forward, it will be crucial for investigators to preregister predictions and look for concordance in relations across algorithm types. However, epigenetic age is still a plausible early marker of the biological cost of disadvantage. If these patterns replicate in other cohorts and in blood, pace-of-aging measures may be a more responsive biomarker for use in looking at the impact of lower socioeconomic status, as well as for evaluating policies that reduce child poverty.

## Supporting information

Supplemental Materials/Analyses

## Data Availability

Data collection for the Future of Families and Child Wellbeing Study was approved by the Institutional Review Boards of Princeton University and Columbia University, and participants provided informed consent (parents) and assent (children). The University of Pittsburgh Institutional Review Board determined that this secondary analysis of de-identified data does not constitute human subjects research.

https://www.icpsr.umich.edu/web/DSDR/studies/31622/

https://github.com/jlhanson5/ffcws-poverty-epigenetic-multiverse

## Data availability

FFCWS public-use survey data and saliva DNA methylation data, including the epigenetic clock estimates, are available to registered users from the Inter-university Consortium for Political and Social Research (ICPSR study 31622) [28]. Analysis code is available on GitHub at https://github.com/jlhanson5/ffcws-poverty-epigenetic-multiverse.

## Author contributions

J.L.H. designed research, performed research, analyzed data, and wrote the paper.

## References

1. R. Poulton, A. Caspi, B. J. Milne, W. M. Thomson, A. Taylor, M. R. Sears, T. E. Moffitt, Association between children’s experience of socioeconomic disadvantage and adult health: A life-course study. Lancet 360, 1640–1645 (2002).

2. G. Fiorito et al., Social adversity and epigenetic aging: A multi-cohort study on socioeconomic differences in peripheral blood DNA methylation. Sci. Rep. 7, 16266 (2017).

3. L. Raffington, D. W. Belsky, M. Kothari, M. Malanchini, E. M. Tucker-Drob, K. P. Harden, Socioeconomic disadvantage and the pace of biological aging in children. Pediatrics 147, e2020024406 (2021).

4. G. Aubert, P. M. Lansdorp, Telomeres and aging. Physiol. Rev. 88, 557–579 (2008).

5. J. H. Cole et al., Brain age predicts mortality. Mol. Psychiatry 23, 1385–1392 (2018).

6. S. Kabacik et al., The relationship between epigenetic age and the hallmarks of aging in human cells. Nat. Aging 2, 484–493 (2022).

7. P. D. Fransquet, J. Wrigglesworth, R. L. Woods, M. E. Ernst, J. Ryan, The epigenetic clock as a predictor of disease and mortality risk: A systematic review and meta-analysis. Clin. Epigenetics 11, 62 (2019).

8. A. T. Lu et al., DNA methylation GrimAge strongly predicts lifespan and healthspan. Aging (Albany NY) 11, 303–327 (2019).

9. S. Marini, K. A. Davis, T. W. Soare, Y. Zhu, M. J. Suderman, A. J. Simpkin, A. D. Smith, E. J. Wolf, C. L. Relton, E. C. Dunn, Adversity exposure during sensitive periods predicts accelerated epigenetic aging in children. Psychoneuroendocrinology 113, 104484 (2020).

10. L. Raffington, P. T. Tanksley, L. Vinnik, A. Sabhlok, M. W. Patterson, T. Mallard, M. Malanchini, Z. Ayorech, E. M. Tucker-Drob, K. Paige Harden, Associations of DNA-methylation measures of biological aging with social disparities in child and adolescent mental health. Clin. Psychol. Sci. 12, 551–562 (2024).

11. L. Raffington, P. T. Tanksley, A. Sabhlok, L. Vinnik, T. Mallard, L. S. King, B. Goosby, K. P. Harden, E. M. Tucker-Drob, Socially stratified epigenetic profiles are associated with cognitive functioning in children and adolescents. Psychol. Sci. 34, 170–185 (2023).

12. C. McCrory, G. Fiorito, A. M. O’Halloran, S. Polidoro, P. Vineis, R. A. Kenny, Early life adversity and age acceleration at mid-life and older ages indexed using the next-generation GrimAge and Pace of Aging epigenetic clocks. Psychoneuroendocrinology 137, 105643 (2022).

13. R. B. Lawn et al., Psychosocial adversity and socioeconomic position during childhood and epigenetic age: Analysis of two prospective cohort studies. Hum. Mol. Genet. 27, 1301–1308 (2018).

14. A. K. Maunakea, K. Phankitnirundorn, R. Peres, C. Dye, R. Juarez, C. Walsh, C. Slavens, S. L. Park, L. R. Wilkens, L. Le Marchand, Socioeconomic status, lifestyle, and DNA methylation age among racially and ethnically diverse adults: NIMHD Social Epigenomics Program. JAMA Netw. Open 7, e2421889 (2024).

15. S. Mrug, M. Barker-Kamps, M. Goering, A. Patki, H. K. Tiwari, Neighborhood disadvantage and parenting in early adolescence predict epigenetic aging and mortality risk in adulthood. J. Youth Adolesc. 53, 258–272 (2024).

16. Q. E. Yuan et al., Neighborhood exposome at birth and trajectories of epigenetic age acceleration across childhood. JAMA Netw. Open 9, e2644321 (2026).

17. K. A. McLaughlin, M. A. Sheridan, K. L. Humphreys, J. Belsky, B. J. Ellis, The value of dimensional models of early experience: Thinking clearly about concepts and categories. Perspect. Psychol. Sci. 16, 1463–1472 (2021).

18. E. M. Crimmins, B. Thyagarajan, M. E. Levine, D. R. Weir, J. Faul, Associations of age, sex, race/ethnicity, and education with 13 epigenetic clocks in a nationally representative U.S. sample: The Health and Retirement Study. J. Gerontol. A Biol. Sci. Med. Sci. 76, 1117–1123 (2021).

19. Y. E. Willems, A. D. Rezaki, M. Aikins, A. Bahl, Q. Wu, D. W. Belsky, L. Raffington, Social determinants of health and epigenetic clocks: A systematic review and meta-analysis of 140 studies. Nat. Hum. Behav. 10, 2016–2028 (2026).

20. S. Steegen, F. Tuerlinckx, A. Gelman, W. Vanpaemel, Increasing transparency through a multiverse analysis. Perspect. Psychol. Sci. 11, 702–712 (2016).

21. G. Hannum et al., Genome-wide methylation profiles reveal quantitative views of human aging rates. Mol. Cell 49, 359–367 (2013).

22. S. Horvath, DNA methylation age of human tissues and cell types. Genome Biol. 14, 3156 (2013).

23. M. E. Levine et al., An epigenetic biomarker of aging for lifespan and healthspan. Aging (Albany NY) 10, 573–591 (2018).

24. D. W. Belsky et al., DunedinPACE, a DNA methylation biomarker of the pace of aging. eLife 11, e73420 (2022).

25. N. E. Reichman, J. O. Teitler, I. Garfinkel, S. S. McLanahan, Fragile Families: Sample and design. Child. Youth Serv. Rev. 23, 303–326 (2001).

26. Bendheim-Thoman Center for Research on Child Wellbeing, The Future of Families and Child Wellbeing Study biomarker appendage: 9- and 15-year follow-up waves (Princeton University, Princeton, NJ, 2023).

27. J. Del Toro, C. Martz, C. D. Freilich, G. Rea-Sandin, K. Markon, S. Cole, R. F. Krueger, S. Wilson, Longitudinal changes in epigenetic age acceleration across childhood and adolescence. JAMA Pediatr. 178, 1298–1306 (2024).

28. [dataset] S. McLanahan et al., Future of Families and Child Wellbeing Study, [United States], 1998-2024 (ICPSR 31622). Inter-university Consortium for Political and Social Research (2026). 10.3886/ICPSR31622.

29. S. Horvath et al., Epigenetic clock for skin and blood cells applied to Hutchinson Gilford Progeria Syndrome and ex vivo studies. Aging (Albany NY) 10, 1758–1775 (2018).

30. B. H. Chen et al., DNA methylation-based measures of biological age: Meta-analysis predicting time to death. Aging (Albany NY) 8, 1844–1865 (2016).

31. D. W. Belsky et al., Quantification of the pace of biological aging in humans through a blood test, the DunedinPoAm DNA methylation algorithm. eLife 9, e54870 (2020).

32. L. M. McEwen et al., The PedBE clock accurately estimates DNA methylation age in pediatric buccal cells. Proc. Natl. Acad. Sci. U.S.A. 117, 23329–23335 (2020).

33. A. T. Higgins-Chen et al., A computational solution for bolstering reliability of epigenetic clocks: Implications for clinical trials and longitudinal tracking. Nat. Aging 2, 644–661 (2022).

34. S. E. Mayer, C. Jencks, Poverty and the distribution of material hardship. J. Hum. Resour. 24, 88–113 (1989).

35. V. J. Felitti, R. F. Anda, D. Nordenberg, D. F. Williamson, A. M. Spitz, V. Edwards, M. P. Koss, J. S. Marks, Relationship of childhood abuse and household dysfunction to many of the leading causes of death in adults: The Adverse Childhood Experiences (ACE) Study. Am. J. Prev. Med. 14, 245–258 (1998).

36. P. Sivakumar, J. L. Hanson, Childhood stress and amygdala-hippocampal volume: A multiverse analysis in adolescents. medRxiv [Preprint] (2026).

37. L. Y. M. Middleton et al., Saliva cell type DNA methylation reference panel for epidemiological studies in children. Epigenetics 17, 161–177 (2022).

38. A. E. Teschendorff, C. E. Breeze, S. C. Zheng, S. Beck, A comparison of reference-based algorithms for correcting cell-type heterogeneity in epigenome-wide association studies. BMC Bioinformatics 18, 105 (2017).

39. U. Simonsohn, J. P. Simmons, L. D. Nelson, Specification curve analysis. Nat. Hum. Behav. 4, 1208–1214 (2020).

40. S. Assari, H. Zare, Race, poverty status at birth, and DNA methylation of youth at age 15. Glob. J. Epidemiol. Infect. Dis. 4, 8–19 (2024).

41. S. O. Roberts, C. Bareket-Shavit, F. A. Dollins, P. D. Goldie, E. Mortenson, Racial inequality in psychological research: Trends of the past and recommendations for the future. Perspect. Psychol. Sci. 15, 1295–1309 (2020).

42. C. Semanaz, A. Ghassabian, S. Delaney, F. Fang, D. R. Williams, H. Tiemeier, Considerations when accounting for race and ethnicity in studies of poverty and neurodevelopment. J. Am. Acad. Child Adolesc. Psychiatry 65, 76–87 (2026).

43. M. Peverill, M. A. Dirks, T. Narvaja, K. L. Herts, J. S. Comer, K. A. McLaughlin, Socioeconomic status and child psychopathology in the United States: A meta-analysis of population-based studies. Clin. Psychol. Rev. 83, 101933 (2021).

44. C. M. Heflin, Dynamics of material hardship in the Women’s Employment Study. Soc. Serv. Rev. 80, 377–397 (2006).

45. R. L. Wagmiller, M. C. Lennon, L. Kuang, P. M. Alberti, J. L. Aber, The dynamics of economic disadvantage and children’s life chances. Am. Sociol. Rev. 71, 847–866 (2006).

46. G. W. Evans, P. Kim, Childhood poverty and health: Cumulative risk exposure and stress dysregulation. Psychol. Sci. 18, 953–957 (2007).

47. C. Gibson-Davis, J. Hanson, E. Jones, P. Miller, E. Votruba-Drzal, Wealth deprivation matters: Net worth poverty and children’s development. Child Dev. Perspect. aadag019 (2026).

48. G. H. Brody, T. Yu, E. Chen, G. E. Miller, Persistence of skin-deep resilience in African American adults. Health Psychol. 39, 921–926 (2020).

49. J. L. Hanson, I. Kahhalé, S. Sen, Integrating data science and neuroscience in developmental psychopathology: Formative examples and future directions. Dev. Psychopathol. 36, 2165–2172 (2024).

50. J. L. Hanson, D. J. Adkins, E. Bacas, P. Zhou, Examining the reliability of brain age algorithms under varying degrees of participant motion. Brain Inform. 11, 9 (2024).

