## Supplemental Materials/Analyses for "Childhood Poverty and Epigenetic Aging in Fourteen Clocks: A Multiverse Analysis of the Future of Families and Child Wellbeing Study"

This file includes:

•	Supplementary Methods: sample and DNA methylation data; sensitivity analyses; variable construction; inference details; child behavior problems (CBCL scoring)

•	Supplementary Results: results for each epigenetic clock; sex-stratified results

•	Figs. S1 to S10; Tables S1 to S8

### **Supplementary Methods**

#### **Sample and DNA methylation data**

DNA methylation. Saliva was collected at the age 9 and age 15 home visits and assayed on the Illumina HumanMethylation450 (450K; 874 children) or Infinium MethylationEPIC (EPIC; 1,165 children) array. Each child's two samples were run on the same array and processed together to minimize between-visit technical variation. Samples were processed across 48 bisulfite-conversion and array batches (20 on the 450K, 28 on the EPIC). The FFCWS biomarker team handled quality control and preprocessing. Probes with high detection P values or low bead counts were removed using ewastools [1]; samples with outlying methylation or bisulfite-conversion values, or a mismatch between methylation-predicted and recorded sex, were excluded; and data were corrected for background, dye bias, and probe-type bias using ENmix and RCP [2, 3].

**Table S1. Sample demographic characteristics.**

| **Characteristic** | **N = 2,039¹** |
| --- | --- |
| Child sex |  |
| Female | 1,014 (49.7%) |
| Male | 1,025 (50.3%) |
| Maternal race and ethnicity |  |
| Black, non-Hispanic | 978 (48.1%) |
| Hispanic | 529 (26.0%) |
| White, non-Hispanic | 456 (22.4%) |
| Other | 71 (3.5%) |
| Maternal education at birth |  |
| Less than high school | 640 (31.4%) |
| High school or equivalent | 627 (30.8%) |
| Some college or technical school | 537 (26.4%) |
| College degree or higher | 231 (11.4%) |
| Maternal age at birth, years | 24.0 (20.0, 29.0) |
| Parents married at birth | 498 (24.4%) |
| Income-to-needs ratio at birth | 1.50 (0.70, 2.80) |
| Below the poverty line (< 1.0) | 665 (32.6%) |
| Below half the poverty line (< 0.5) | 330 (16.2%) |
| DNAm at age 9: n; age, years | 1,971; 9.34 (9.17, 9.59) |
| DNAm at age 15: n; age, years | 1,974; 15.34 (15.09, 15.93) |
| Methylation array (child level) |  |
| Illumina 450K | 874 (42.9%) |
| Illumina EPIC | 1,165 (57.1%) |

¹Median (Q1, Q3); n (%). Percentages are calculated among non-missing responses; missing data ranged from n = 0 (child sex, income-to-needs) to n = 5 (maternal race and ethnicity).

#### **Sensitivity analyses**

**Table S2. Association of early-life poverty with epigenetic clocks, by clock family, across sensitivity analyses.**

| **Analysis (No. of specifications)** | **Pace of aging** | **Second generation** | **Pediatric** | **First generation** |
| --- | --- | --- | --- | --- |
| Primary: all 9 measures, both ages (18,144) | 0.051 (50%), .002 | 0.022 (25%), .002 | −0.004 (2%), .60 | −0.027 (30%), .002 |
| Age 9 only (9,072) | 0.058 (55%), .002 | 0.023 (23%), .006 | −0.008 (3%), .56 | −0.029 (30%), .004 |
| Age 15 only (9,072) | 0.048 (46%), .002 | 0.022 (27%), .014 | 0.000 (1%), .97 | −0.025 (29%), .008 |
| Fixed sample, same 1,684 children (18,144) | 0.049 (44%), .002 | 0.023 (24%), .002 | −0.003 (1%), .74 | −0.029 (31%), .002 |

Each cell gives the median β across specifications (SD of clock per SD of poverty; positive values indicate older or faster epigenetic aging with more poverty), the percentage of specifications with P < .05 in either direction (in parentheses), and the permutation P for the median (500 permutations; smallest attainable P = .002). A Freedman–Lane residual permutation gave the same family-level verdicts (P = .002, .002, .53 and .002 for the first row), and HC3 heteroskedasticity-robust standard errors changed the percentage of significant specifications by at most 1 point (Table S5).

#### **Variable construction**

All variables came from the public-use FFCWS data (ICPSR 31622): the core survey (DS0001) and the biomarker file (DS0008), merged on the family identifier. In the survey files, negative codes (not in wave, skip, missing, don't know, refused) were treated as missing. In the biomarker file, missing values are coded as blank and negative clock values are valid (for example, PhenoAge is often negative in children), so no missing-code rule was applied to clocks.

Clocks. Each child was assayed on one array (450K or EPIC) at both ages. For each age (9, 15) and array, each of the 14 clocks was standardized to mean 0 and SD 1 across all children with data. Cell-composition estimates (saliva epithelial proportion; EpiDISH epithelial and fibroblast proportions), chronological age at sample collection, and processing batch came from the same file.

Income-to-needs. Household income-to-needs ratios were available at birth and ages 1, 3, 5 and 9. Ratios between −0.01 and 0 (zero or negative income) were set to 0. Continuous measures were transformed as −log(max(ratio, 0.05)) so that higher values indicate greater poverty and zero income maps to a finite value. Summary measures required a minimum number of observed waves. The mean ratio from birth to age 9 and the share of waves below the poverty line needed at least 3. The mean ratio from birth to age 3 needed 2 of 3, and the mean ratio at ages 5 and 9 needed both.

Material hardship. At ages 1, 3, 5 and 9, mothers reported whether specific hardships had occurred in the past year (1 = yes, 2 = no). Items describing coping strategies (cutting back on clothes, working overtime) and counts of days without telephone service were excluded. Each wave's score was the share of items endorsed, computed if at least half of that wave's items were answered. Cumulative hardship was the mean of the wave scores, computed if at least 3 of 4 waves were scored. Item sets differ across waves (8 to 12 items), so wave scores are not strictly comparable.

Childhood adversity. Eight adversity categories were coded as present if any observed item at any wave was positive, absent if at least one item was observed and none was positive, and missing otherwise (Table S4). Conflict Tactics Scales items counted as present for any frequency in the past year or for 'yes, but not in the past year'. The ACE share was the proportion of categories present among children with at least 6 of 8 observed.

Covariates. The covariates were child sex; maternal race and ethnicity at baseline (White, Black, Hispanic, other; White as reference); maternal age at birth (years, linear); any smoking during pregnancy; and low birth weight. Multiple births would have been excluded, but none were present in this sample. Exposures and the ACE share were standardized within each age among children with DNA methylation data.

**Table S3. Construction of exposure and adjustment variables.**

| **Measure** | **FFCWS source variables (waves)** | **Construction** |
| --- | --- | --- |
| **Poverty (exposure)** | | |
| Income-to-needs at birth | CM1INPOV (birth) | −log(ratio), ratio floored at 0.05 |
| Below poverty at birth | CM1INPOV | Ratio < 1.0 (0/1) |
| Deep poverty at birth | CM1INPOV | Ratio < 0.5 (0/1) |
| Mean ratio, birth to 9 | CM1INPOV, CM2-CM5POVCO (birth, 1, 3, 5, 9) | −log(mean ratio); ≥ 3 waves observed |
| Share of waves in poverty, birth to 9 | CM1INPOV, CM2-CM5POVCO (birth, 1, 3, 5, 9) | Proportion of observed waves with ratio < 1.0; ≥ 3 waves |
| Mean ratio, birth to 3 | CM1INPOV, CM2POVCO, CM3POVCO | −log(mean ratio); ≥ 2 waves |
| Mean ratio, 5 to 9 | CM4POVCO, CM5POVCO | −log(mean ratio); both waves |
| **Material hardship (exposure)** | | |
| Hardship at age 9 | M5F23A-K (11 items) | Share of items endorsed (yes = 1, no = 0); ≥ half of items answered |
| Cumulative hardship, 1 to 9 | M2H19A-L (12), M3I23A-H (8), M4I23A-K,N (12), M5F23A-K (11) | Mean of per-wave shares; ≥ 3 of 4 waves. Coping items (cutting back on clothes, overtime) and day counts excluded |
| **Childhood adversity (adjustment for potential confounding)** | | |
| Physical abuse | CTS-PC: P3J3, P3J4 (age 3), P4G3, P4G4 (5), P5Q1C, P5Q1D (9) | Caregiver shook the child or hit the child with a belt or hard object (ever) |
| Emotional abuse | CTS-PC: P3J8, J9, J14; P4G8, G9, G14; P5Q1H, Q1I, Q1N | Swore or cursed at, threatened to send away, or called the child dumb or lazy (ever) |
| Neglect | CTS-PC: P3J15-J18 (3), P4G15-G18 (5) | Left child home alone; unable to show love, ensure food, or obtain medical care |
| Intimate partner violence | M2D6H/I, M2D8H/I, M2E8H/I, M3D7H/I, M3D9H/I, M3E23H/I, M4D7H/I, M4D9H/I, M4E23H/I, M5C6H/I, M5D20H/I | Mother slapped, kicked, or hit with a fist or object by father or partner, often or sometimes |
| Maternal depression | CM2-CM5MD_CASE_CON (1, 3, 5, 9) | Met CIDI-SF criteria for major depression (conservative) |
| Household substance use | CM3ALC_CASE, CM3DRUG_CASE (3); P3J19, P4G19 (3, 5) | Maternal alcohol or drug dependence, or caregiver too drunk or high to care for the child |
| Paternal incarceration | CM2-CM5FFEVJAIL (1, 3, 5, 9) | Father ever incarcerated (mother and father reports) |
| Parental separation | CM1-CM5RELF (birth to 9) | Biological parents not married or cohabiting at any wave |
| ACE share | The eight categories above | Proportion of categories present; ≥ 6 of 8 observed |

Note. Income-to-needs ratios between −0.01 and 0 (zero or negative income) were set to 0; negative missing codes were set to missing. Each adversity category was coded 1 if reported at any wave. CTS-PC items were coded as present for any frequency in the past year or ‘yes, but not in the past year’. Negative FFCWS codes (e.g., not in wave, refused, don’t know, skip) were treated as missing. Exposures were standardized within each age in the DNAm sample before analysis.

**Table S4. Childhood adversity categories, birth to age 9: construction and prevalence.**

| **Category** | **FFCWS items (child age at wave)** | **Coded present if** | **% present (n)** |
| --- | --- | --- | --- |
| **Physical abuseᵃ** | CTS-PC P3J3, P3J4 (3); P4G3, P4G4 (5); caregiver self-administered P5Q1C, P5Q1D (9) | Caregiver shook the child or hit the child with a belt or hard object | 57.9 (2,032) |
| **Emotional abuseᵃ** | CTS-PC P3J8, J9, J14 (3); P4G8, G9, G14 (5); caregiver self-administered P5Q1H, Q1I, Q1N (9) | Caregiver swore or cursed at, threatened to send away, or called the child dumb or lazy | 58.9 (2,033) |
| **Neglect** | CTS-PC P3J15–J18 (3); P4G15–G18 (5) | Child left home alone; caregiver unable to show love, ensure food, or obtain medical care | 16.9 (1,851) |
| **Intimate partner violence** | M2D6H/I, M2D8H/I, M2E8H/I (1); M3D7H/I, M3D9H/I, M3E23H/I (3); M4D7H/I, M4D9H/I, M4E23H/I (5); M5C6H/I, M5D20H/I (9) | Mother slapped, kicked, or hit with a fist or object by the father or a partner, often or sometimes | 12.8 (2,025) |
| **Maternal depression** | CM2–CM5MD_CASE_CON (1, 3, 5, 9) | Mother met CIDI-SF criteria for major depression (conservative) | 31.8 (2,037) |
| **Maternal substance use** | CM3ALC_CASE, CM3DRUG_CASE (3); P3J19 (3), P4G19 (5) | Maternal alcohol or drug dependence, or caregiver too drunk or high to care for the child | 2.2 (1,979) |
| **Paternal incarceration** | CM2–CM5FFEVJAIL (1, 3, 5, 9) | Father ever incarcerated (mother and father reports) | 49.3 (2,039) |
| **Parental separationᵇ** | CM1–CM5RELF (birth, 1, 3, 5, 9) | Biological parents neither married nor cohabiting at any wave | 70.3 (2,039) |
| **ACE share** | The 8 categories above | Proportion of categories present, if at least 6 of 8 observed | Mean 0.38 (SD 0.21; 2,027) |

Each category was coded present if reported at any wave, absent if observed at one or more waves and never reported, and missing if never observed. Percentages are among children with saliva DNA methylation data at age 9 or 15 (N = 2,039) who had that category observed. Negative FFCWS codes (not in wave, refused, don’t know, skip) were treated as missing. Abbreviations: CTS-PC, Parent-Child Conflict Tactics Scales; CIDI-SF, Composite International Diagnostic Interview Short Form.

ᵃ FFCWS did not administer the CTS-PC severe-assault items, so these categories mostly capture harsh discipline; any frequency in the past year, or “yes, but not in the past year,” counted as present.

ᵇ Includes parents who never lived together.

#### **Inference details**

Specification-level estimates. Each specification was an ordinary least-squares regression of a standardized clock on a standardized exposure and chronological age. It added the covariates, cell-composition estimates, array or batch terms, and adversity adjustment that the specification called for, and it was fit to the complete cases for its variables. Unused batch levels were dropped within each specification.

Permutation test (primary). Within each age, the full set of exposure measures was shuffled jointly across children, leaving each child's clocks, covariates and adjustment variables in place. All specifications were then re-estimated, and every group summary (median β; shares significant in each direction) was recomputed. Permutation k used random seed 20260928 + k, for 500 permutations. For a median, P was (1 + the number of permutations with an absolute median at least as large as the observed one) / 501. For a share, P was (1 + the number at least as large) / 501. The smallest attainable P value is therefore .002.

Seeds. To check Monte Carlo variation, the full permutation test was repeated with seeds 21260928 and 22260928 (spaced so that no permutation seed is reused).

Freedman–Lane permutation. Shuffling the exposures also breaks their correlation with the covariates. As a check, we regressed the clock on every term except the exposure for each specification. The residuals were permuted across children and added back to the fitted values, and the full model was refit [4, 5]. As in the primary test, specifications were kept coupled within a permutation: each permutation drew one random ordering of all children at each age. Some complete-case samples excluded children. For those specifications, the ordering was restricted to the sample by following the permutation cycle until it returned to an included child. We ran 500 permutations.

Robust standard errors. Significance for every specification was recomputed with HC3 heteroskedasticity-robust standard errors [6].

Mixed model. We fit a linear mixed model pooling both ages for one representative specification per clock (lme4). That specification used the mean income-to-needs ratio from birth to 9; child sex and maternal race and ethnicity; an array indicator; and no cell or adversity adjustment. The model had fixed effects for age at collection and wave and a random intercept for each child.

Sex-stratified test. The multiverse was refit separately in girls and boys, omitting the sex covariate and keeping the full-sample standardization of clocks and exposures. For each clock and family, the statistic was the median, across matched specifications, of the girls-minus-boys difference in β. Its null distribution came from 500 permutations that shuffled sex across children (keeping each child's two ages together); P values were adjusted for the 14 clocks with the Holm method (Table S8).

**Table S5. Family-level inference under alternative approaches (all 9 poverty measures, both ages).**

| **Clock family** | **Permutation P, seed 1** | **Permutation P, seed 2** | **Permutation P, seed 3** | **Freedman–Lane P** | **% significant, classical SE** | **% significant, HC3 SE** |
| --- | --- | --- | --- | --- | --- | --- |
| Pace of aging | .002 | .002 | .002 | .002 | 50.4 | 50.3 |
| Second generation | .002 | .002 | .002 | .002 | 24.9 | 24.4 |
| Pediatric | .59 | .62 | .60 | .53 | 1.7 | 1.9 |
| First generation | .002 | .002 | .002 | .002 | 29.9 | 29.1 |

Permutation P values are for the median β (500 permutations each; smallest attainable P = .002). Seeds 1-3: 20260928, 21260928, 22260928. Freedman–Lane P and HC3 percentages are from a second, independently written analysis pipeline that reproduced all 18,144 estimates from the same data and specifications. % significant counts specifications with P < .05 in either direction.

#### **Child behavior problems (CBCL scoring)**

Child behavior problems were used only in a supplementary check of the exposure measures, not in the primary analysis. At age 9, the primary caregiver completed the Child Behavior Checklist for ages 6 to 18 (CBCL/6-18) [7]; at age 15, a short form of selected CBCL items. FFCWS codes responses 1 (not true), 2 (somewhat or sometimes true) and 3 (very true or often true); we recoded them to the standard 0 to 2.

No scored scales are distributed with the public-use data, so we scored scales by assigning items to CBCL syndromes by content (Table S6). At age 9, Internalizing was the sum of the Anxious/Depressed (13 items), Withdrawn/Depressed (8) and Somatic Complaints (11) items, and Externalizing the sum of the Rule-Breaking (17) and Aggressive Behavior (18) items. At age 15, Internalizing used 8 items and Externalizing 20. Scores were prorated (mean of answered items × number of items) when at least 90% of a scale's items were answered. Internal consistency (Cronbach α) was .88 (internalizing) and .91 (externalizing) at age 9, and .79 and .89 at age 15. Raw scores are not normed T scores.

**Table S6. CBCL items assigned to each scale.**

| **FFCWS variable** | **Item (caregiver report)** |
| --- | --- |
| **Age 9 (CBCL/6-18): Anxious/Depressed** | |
| P5Q3M | Cries a lot |
| P5Q3AB | Fears certain animals/situations/places other than school |
| P5Q3AC | Fears going to school |
| P5Q3AD | Fears he or she might do something bad |
| P5Q3AE | Feels he or she has to be perfect |
| P5Q3AF | Feels or complains that no one loves him or her |
| P5Q3AH | Feels worthless or inferior |
| P5Q3AQ | Is nervous, highstrung, or tense |
| P5Q3AV | Is too fearful or anxious |
| P5Q3AX | Feels too guilty |
| P5Q3BQ | Is self-conscious or easily embarrassed |
| P5Q3CK | Talks about killing self |
| P5Q3DB | Worries |
| **Age 9 (CBCL/6-18): Withdrawn/Depressed** | |
| P5Q3E | Enjoys very little |
| P5Q3AO | Would rather be alone than with others |
| P5Q3BK | Refuses to talk |
| P5Q3BO | Is secretive, keeps things to self |
| P5Q3BU | Is shy or timid |
| P5Q3CU | Is underactive, slow moving, or lacks energy |
| P5Q3CV | Is unhappy, sad, or depressed |
| P5Q3DA | Is withdrawn, doesn't get involved with others |
| **Age 9 (CBCL/6-18): Somatic Complaints** | |
| P5Q3AS | Has nightmares |
| P5Q3AU | Is constipated, doesn't have bowel movements |
| P5Q3AW | Feels dizzy or lightheaded |
| P5Q3AZ | Is overtired without good reason |
| P5Q3BB1 | Has physical problems without known medical cause: aches or pains |
| P5Q3BB2 | Has physical problems without known medical cause: headaches |
| P5Q3BB3 | Has physical problems without known medical cause: nausea |
| P5Q3BB4 | Has physical problems without known medical cause: problems with ey |
| P5Q3BB5 | Has rashes other skin problems without known medical cause |
| P5Q3BB6 | Has stomach aches or cramps without known medical cause. |
| P5Q3BB7 | Has vomiting, throwing up without known medical cause. |
| **Age 9 (CBCL/6-18): Rule-Breaking Behavior** | |
| P5Q3B | Drinks alcohol without parents' approval |
| P5Q3X | Doesn't seem to feel guilty after misbehaving |
| P5Q3AA | Breaks rules at home, school, or elsewhere |
| P5Q3AL | Hangs around with others who get in trouble |
| P5Q3AP | Lies or cheats |
| P5Q3BI | Prefers being with older kids |
| P5Q3BM | Runs away from home |
| P5Q3BR | Sets fires |
| P5Q3BS | Has sexual problems |
| P5Q3BZ | Steals at home |
| P5Q3CA | Steals outside the home |
| P5Q3CJ | Swears or uses obscene language |
| P5Q3CP | Thinks about sex too much |
| P5Q3CR | Smokes, chews, or sniffs tobacco |
| P5Q3CT | Is truant, skips school |
| P5Q3CX | Uses alcohol or drugs for nonmedical purposes |
| P5Q3CY | Vandalizes |
| **Age 9 (CBCL/6-18): Aggressive Behavior** | |
| P5Q3C | Argues a lot |
| P5Q3O | Is cruel, bullies, or shows meanness to others |
| P5Q3R | Demands a lot of attention |
| P5Q3S | Destroys his or her own things |
| P5Q3T | Destroys things belonging to family or others |
| P5Q3U | Is disobedient at home |
| P5Q3V | Is disobedient at school |
| P5Q3AJ | Gets in many fights |
| P5Q3BC | Physically attacks people |
| P5Q3BN | Screams a lot |
| P5Q3CF | Is stubborn, sullen, or irritable |
| P5Q3CG | Has sudden changes in mood or feelings |
| P5Q3CH | Sulks a lot |
| P5Q3CI | Is suspicious |
| P5Q3CN | Teases a lot |
| P5Q3CO | Has temper tantrums or a hot temper |
| P5Q3CQ | Threatens people |
| P5Q3CW | Is unusually loud |
| **Age 15 (short form): Internalizing** | |
| P6B36 | Cries a lot |
| P6B40 | Feels worthless or inferior |
| P6B52 | Is nervous, highstrung, or tense |
| P6B53 | Is too fearful or anxious |
| P6B54 | Feels too guilty |
| P6B65 | Is underactive, slow moving, or lacks energy |
| P6B66 | Is unhappy, sad, or depressed |
| P6B68 | Worries |
| **Age 15 (short form): Externalizing** | |
| P6B35 | Is cruel, bullies, or shows meanness to others |
| P6B37 | Destroys things belonging to family or others |
| P6B38 | Is disobedient at home |
| P6B39 | Is disobedient at school |
| P6B41 | Gets in many fights |
| P6B42 | Physically attacks people |
| P6B43 | Is stubborn, sullen, or irritable |
| P6B44 | Has temper tantrums or a hot temper |
| P6B45 | Threatens people |
| P6B49 | Doesn't seem to feel guilty after misbehaving |
| P6B50 | Hangs around with others who get in trouble |
| P6B51 | Lies or cheats |
| P6B57 | Is unusually loud |
| P6B59 | Argues a lot |
| P6B60 | Runs away from home |
| P6B61 | Sets fires |
| P6B62 | Steals at home |
| P6B63 | Steals outside the home |
| P6B64 | Swears or uses obscene language |
| P6B67 | Vandalizes |

Age-9 Internalizing = Anxious/Depressed + Withdrawn/Depressed + Somatic Complaints; Externalizing = Rule-Breaking + Aggressive. Somatic item BB8 (other physical problems) and attention, thought and social-problem items were not scored. Age-15 attention items (P6B46-48, P6B58), clinging (P6B56) and sleep (P6B55) were not scored. Item wording is abbreviated from the FFCWS codebook.

### **Supplementary Results**

**Table S7. Association of early-life poverty with each epigenetic clock.**

| **Clock** | **Median β (IQR), both ages** | **% significant + / −** | **Permutation P** | **Age 9: median β (P)** | **Age 15: median β (P)** |
| --- | --- | --- | --- | --- | --- |
| **Pace of aging** | | | | | |
| DunedinPACE | +0.057* (+0.030 to +0.079) | 57.6 / 0.0 | .002 | +0.057* (.002) | +0.056* (.002) |
| DunedinPoAm | +0.047* (+0.025 to +0.071) | 43.3 / 0.0 | .002 | +0.058* (.002) | +0.042* (.01) |
| **Second generation** | | | | | |
| GrimAge | +0.041* (+0.023 to +0.058) | 44.4 / 0.0 | .002 | +0.038* (.002) | +0.046* (.002) |
| GrimAge (PC) | +0.031* (+0.013 to +0.049) | 37.7 / 0.0 | .002 | +0.033* (.004) | +0.028* (.008) |
| PhenoAge | +0.015 (+0.002 to +0.028) | 3.4 / 0.0 | .15 | +0.017 (.28) | +0.013 (.38) |
| PhenoAge (PC) | +0.008 (−0.006 to +0.024) | 14.0 / 0.1 | .15 | +0.008 (.31) | +0.008 (.24) |
| **Pediatric** | | | | | |
| PedBE | −0.004 (−0.017 to +0.008) | 0.2 / 1.5 | .59 | −0.008 (.56) | +0.000 (.97) |
| **First generation** | | | | | |
| Horvath | −0.046* (−0.064 to −0.017) | 0.0 / 44.2 | .002 | −0.044* (.002) | −0.047* (.008) |
| Horvath (PC) | −0.040* (−0.066 to −0.021) | 0.1 / 42.1 | .002 | −0.043* (.004) | −0.036* (.008) |
| Skin-and-blood (PC) | −0.045* (−0.082 to −0.017) | 0.0 / 49.3 | .002 | −0.047* (.004) | −0.043* (.004) |
| Skin-and-blood | −0.020 (−0.032 to −0.007) | 0.0 / 2.0 | .07 | −0.028 (.07) | −0.014 (.38) |
| Hannum | −0.011 (−0.024 to +0.001) | 0.5 / 7.4 | .12 | −0.010 (.34) | −0.012 (.20) |
| Hannum (PC) | −0.041* (−0.062 to −0.027) | 0.5 / 57.2 | .002 | −0.042* (.002) | −0.041* (.002) |
| Hannum (weighted) | −0.008 (−0.022 to +0.003) | 1.1 / 5.1 | .29 | −0.007 (.55) | −0.011 (.28) |

*Median β with permutation P < .05 (500 permutations). Each clock has 1,296 specifications (648 per age): 9 poverty measures × 3 covariate sets × 3 cell-composition adjustments × 4 array/batch options × 2 adversity adjustments, at each age. β is SD of clock per SD of poverty; positive values indicate older or faster epigenetic aging with more poverty. % significant + / −: percentage of specifications with P < .05 in the positive / negative direction. Permutation P is for the median β (500 permutations; smallest attainable P = .002). PC, principal-component version [8].

**Table S8. Sex-stratified associations of early-life poverty with epigenetic clocks.**

| **Clock family or clock** | **Girls: median β (% sig), P** | **Boys: median β (% sig), P** | **Girls − boys** | **Permutation P** | **Holm P** |
| --- | --- | --- | --- | --- | --- |
| **A. Clock families: estimates within each sex** | | | | | |
| Pace of aging | +0.039 (22%), .006 | +0.064 (45%), .002 | −0.023 | .21 | .63 |
| Second generation | +0.021 (15%), .01 | +0.025 (19%), .004 | −0.002 | .91 | 1.00 |
| Pediatric | −0.022 (8%), .08 | +0.018 (10%), .15 | −0.045 | .03 | .11 |
| First generation | −0.033 (25%), .002 | −0.024 (16%), .008 | −0.004 | .82 | 1.00 |
| **B. Individual clocks: sex difference** | | | | | |
| DunedinPACE |  |  | −0.011 | .58 | 1.00 |
| DunedinPoAm |  |  | −0.034 | .18 | 1.00 |
| GrimAge |  |  | −0.020 | .35 | 1.00 |
| GrimAge (PC) |  |  | −0.002 | .92 | 1.00 |
| PhenoAge |  |  | +0.006 | .81 | 1.00 |
| PhenoAge (PC) |  |  | +0.007 | .63 | 1.00 |
| PedBE |  |  | −0.045 | .03 | .39 |
| Horvath |  |  | −0.005 | .86 | 1.00 |
| Horvath (PC) |  |  | +0.008 | .77 | 1.00 |
| Skin-and-blood (PC) |  |  | −0.004 | .89 | 1.00 |
| Skin-and-blood |  |  | −0.046 | .12 | 1.00 |
| Hannum |  |  | +0.002 | .88 | 1.00 |
| Hannum (PC) |  |  | −0.000 | .98 | 1.00 |
| Hannum (weighted) |  |  | −0.002 | .88 | 1.00 |

Girls (n ≈ 1,014) and boys (n ≈ 1,025) were analyzed separately (18,144 specifications each), keeping the full-sample standardization so estimates are comparable. Girls − boys: median, across matched specifications, of the difference in β. Permutation P: 500 permutations shuffling sex across children (both ages kept together); Holm P adjusts within families (panel A, 4 tests) and within clocks (panel B, 14 tests). Minimum difference detectable with 80% power (2.8 × the null SD of the statistic): pace of aging 0.051, second generation 0.043, pediatric 0.058, first generation 0.048. Estimates are from the second, independently written analysis pipeline (Table S5).

### **Supplementary Figures**

**Fig. S1. Participant flow (STROBE).**

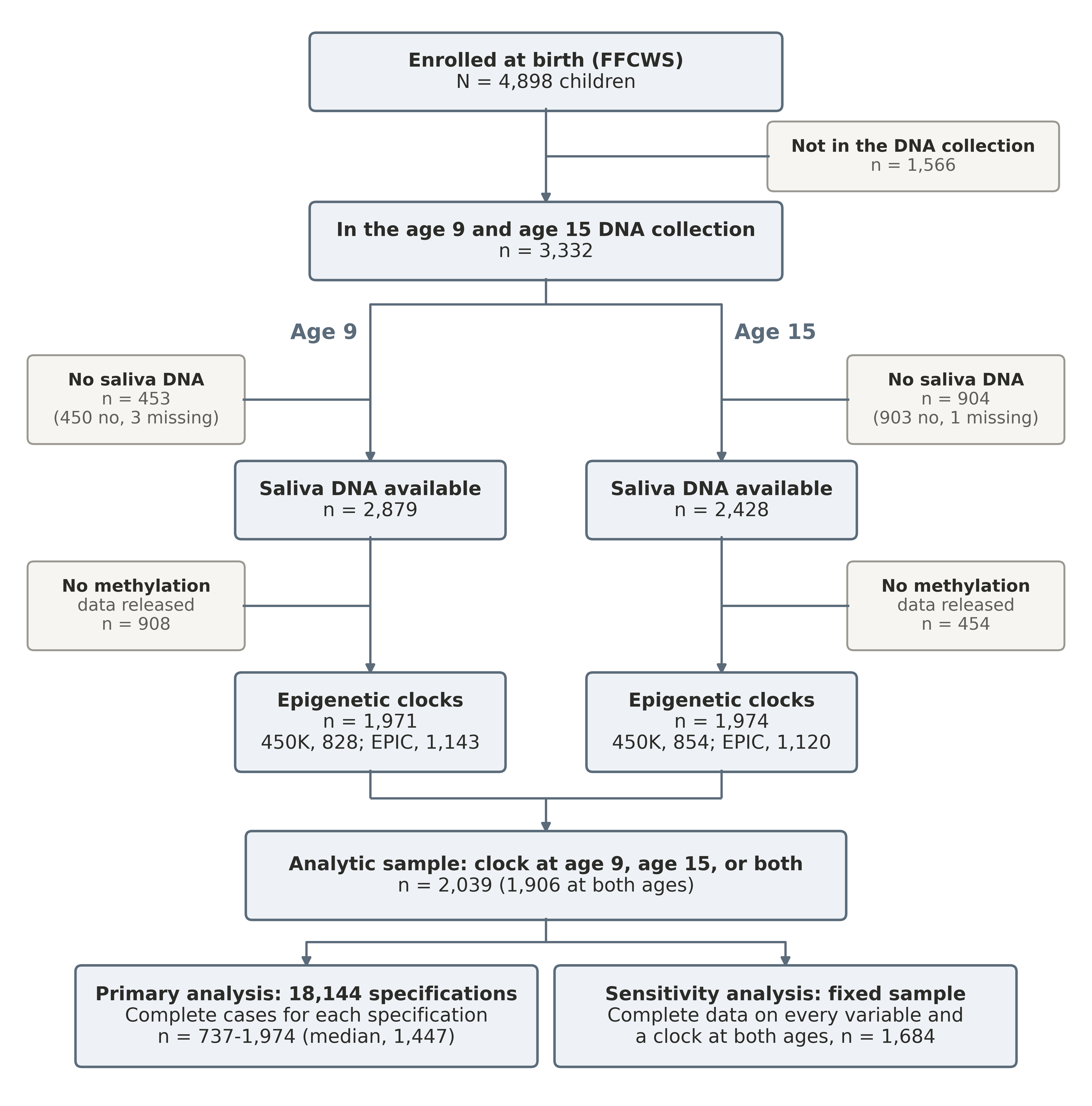

Children at each step from enrollment to the analytic sample. DNA availability is from the FFCWS biomarker file; the 1,566 children coded as not in the DNA collection carry that code at both ages. Children with saliva DNA but no epigenetic clock estimates in the public-use file are counted as having no methylation data released. The analytic sample is every child with a clock at age 9 or age 15. Each specification used the complete cases for its own variables, so its sample ranged from 737 to 1,974 children; the fixed sample used in a sensitivity analysis had every variable observed and a clock at both ages. 450K, Illumina HumanMethylation450; EPIC, Illumina MethylationEPIC; FFCWS, Future of Families and Child Wellbeing Study; STROBE, Strengthening the Reporting of Observational Studies in Epidemiology.

**Fig. S2. Correlations among the 14 epigenetic clocks.**

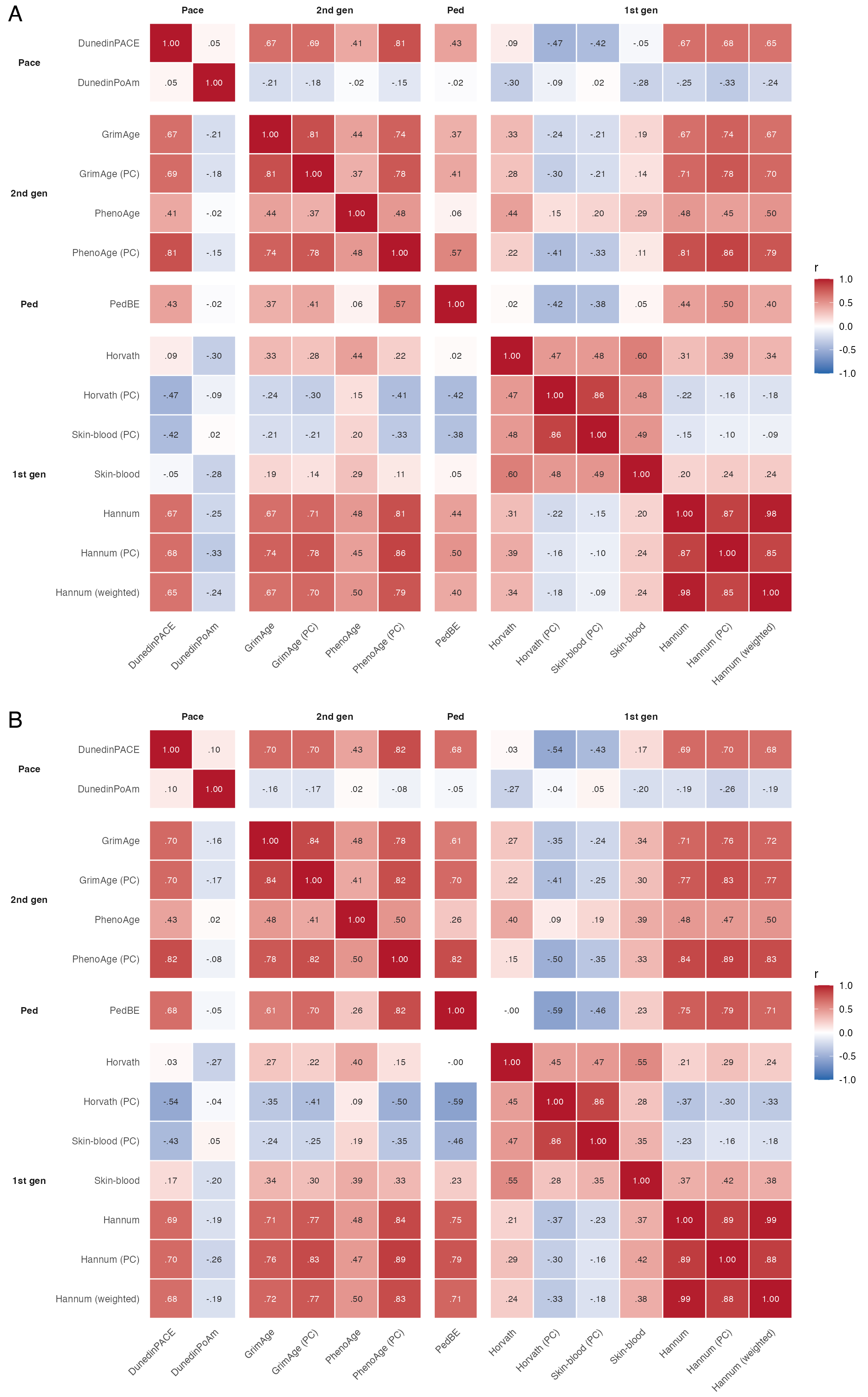

Pearson correlations of age acceleration at age 9 (A; n = 1,971) and age 15 (B; n = 1,974). Each clock was residualized on chronological age within each age × array block, standardized, and pooled across arrays; correlations use pairwise-complete data. Ped, pediatric; PC, principal-component version.

**Fig. S3. Shrinkage of the poverty estimate when race and ethnicity are added.**

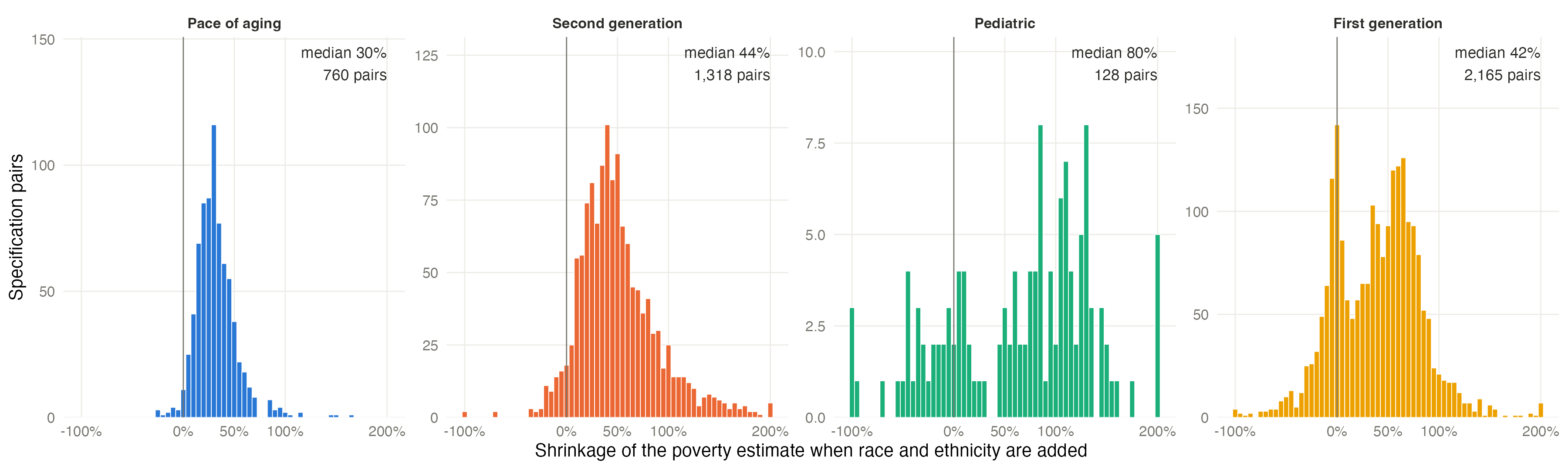

Shrinkage = 1 − (estimate with sex and maternal race and ethnicity) / (estimate with sex only), for pairs of specifications that match on every other choice. Pairs with a sex-only estimate of |β| ≤ 0.02 were excluded because the ratio is unstable near zero, leaving 4,371 pairs (pooled median shrinkage, 39%). Values beyond −100% and 200% are shown at those limits. Shrinkage above 100% means the estimate changed sign.

**Fig. S4. Poverty estimates at age 9 vs. age 15.**

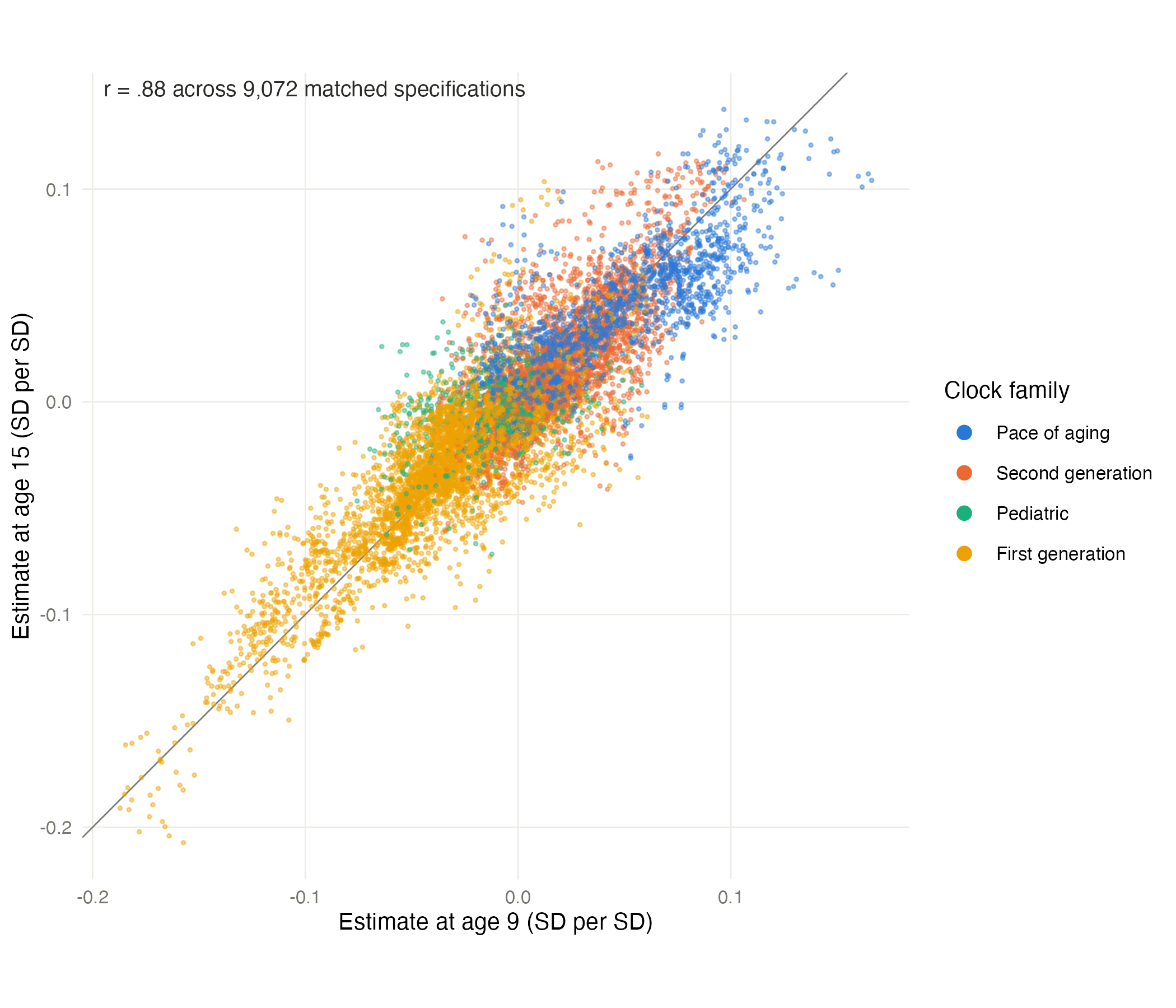

Each point is one specification fit at both ages (9,072 matched pairs; r = .88), colored by clock family. The line marks equal estimates at the two ages.

**Fig. S5. Specification curves with complete cases per specification vs. one fixed sample.**

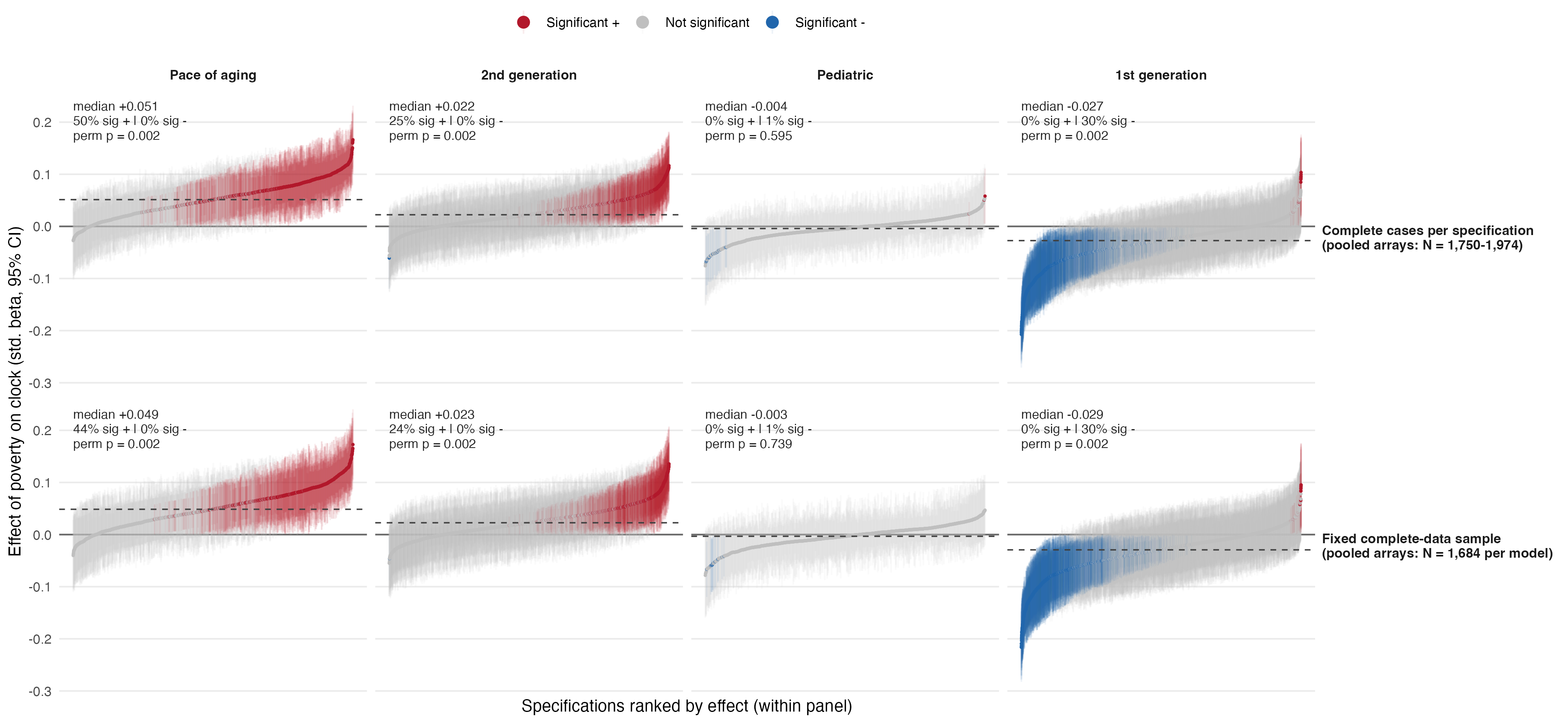

Top row: each specification fit to the complete cases for its own variables (both-array options, N = 1,750-1,974). Bottom row: every specification fit to the same 1,684 children, who had every poverty measure, covariate, cell estimate and the ACE share observed and a clock at both ages; the 450K-only and EPIC-only options are subsets of this sample. Specifications are ranked by estimate within each panel, with 95% CIs. Red, significantly positive; blue, significantly negative; gray, not significant. Dashed line, median; P is the permutation P for the median (500 permutations). ACE, adverse childhood experience.

**Fig. S6. Mixed model pooling both ages vs. separate-age estimates.**

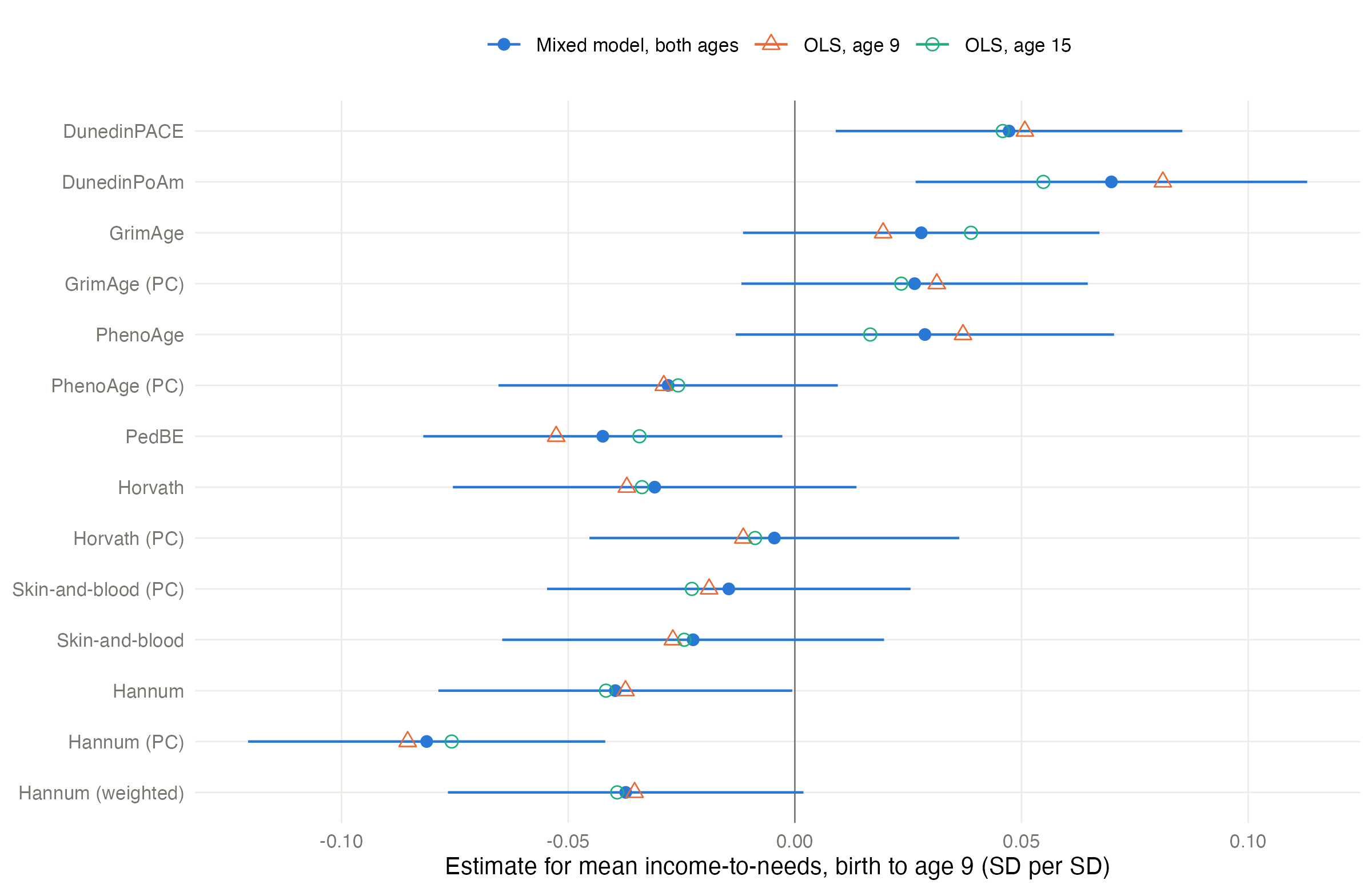

One representative specification per clock: mean income-to-needs ratio from birth to age 9; child sex and maternal race and ethnicity; array indicator; no cell or adversity adjustment. The mixed model pooled both ages, with fixed effects for age at collection and wave and a random intercept for each child (bars, 95% CI). OLS estimates are from the separate age 9 and age 15 fits. OLS, ordinary least squares; PC, principal-component version.

**Fig. S7. Poverty and epigenetic clocks in girls and boys.**

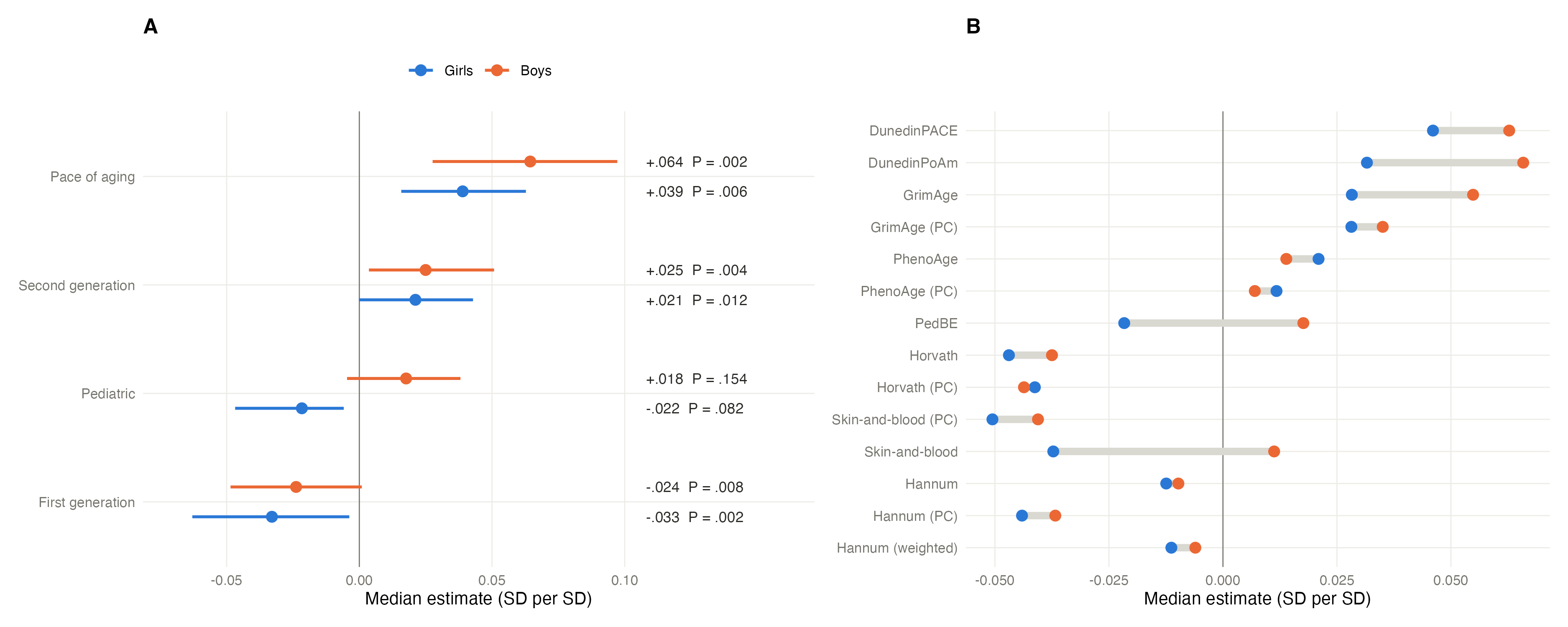

The multiverse was refit separately in girls (n ≈ 1,014) and boys (n ≈ 1,025), keeping the full-sample standardization so estimates are comparable. (A) Median estimate for each clock family (bars, IQR) across 18,144 specifications per sex, with the permutation P for the median (500 permutations). (B) Median estimate for each clock (1,296 specifications per clock and sex). Tests of the girl-boy difference are in Table S8; no clock or family differed after Holm correction. PC, principal-component version.

**Fig. S8. Permutation null distributions under two schemes.**

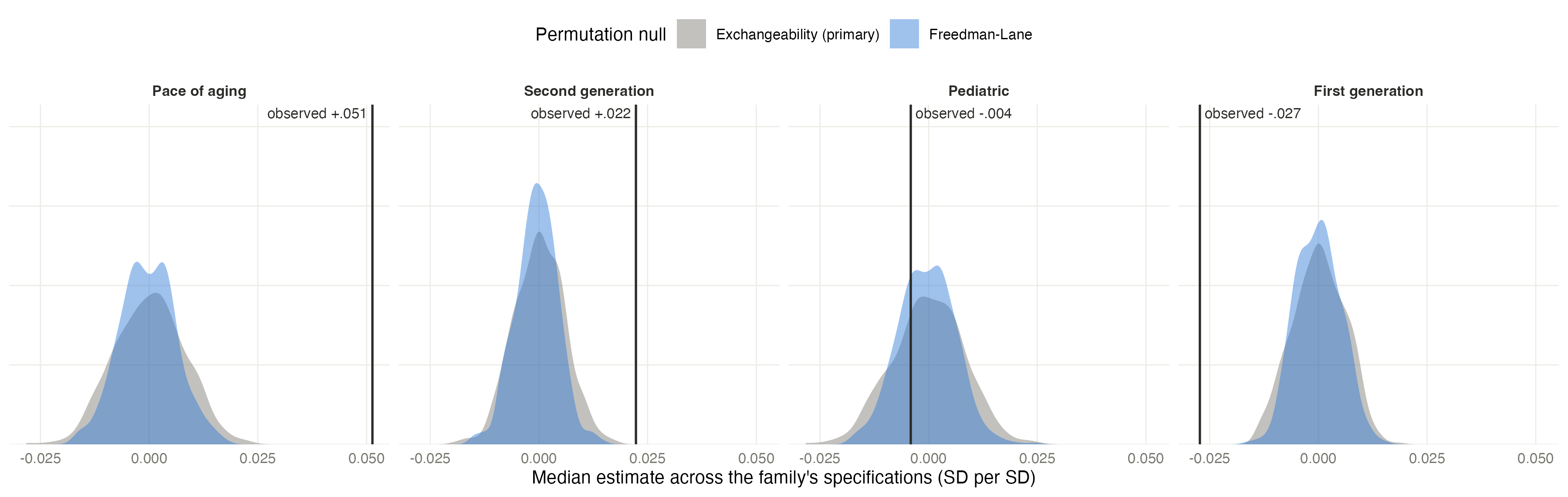

Null distributions of each clock family's median estimate over 500 permutations, from shuffling the exposures across children (exchangeability; the primary test) and from Freedman-Lane residual permutation. The vertical line is the observed median across all 9 poverty measures and both ages. Null draws are from the second, independently written analysis pipeline (Table S5); P values for both schemes are in Table S5.

**Fig. S9. Early-life poverty and child behavior problems at age 9.**

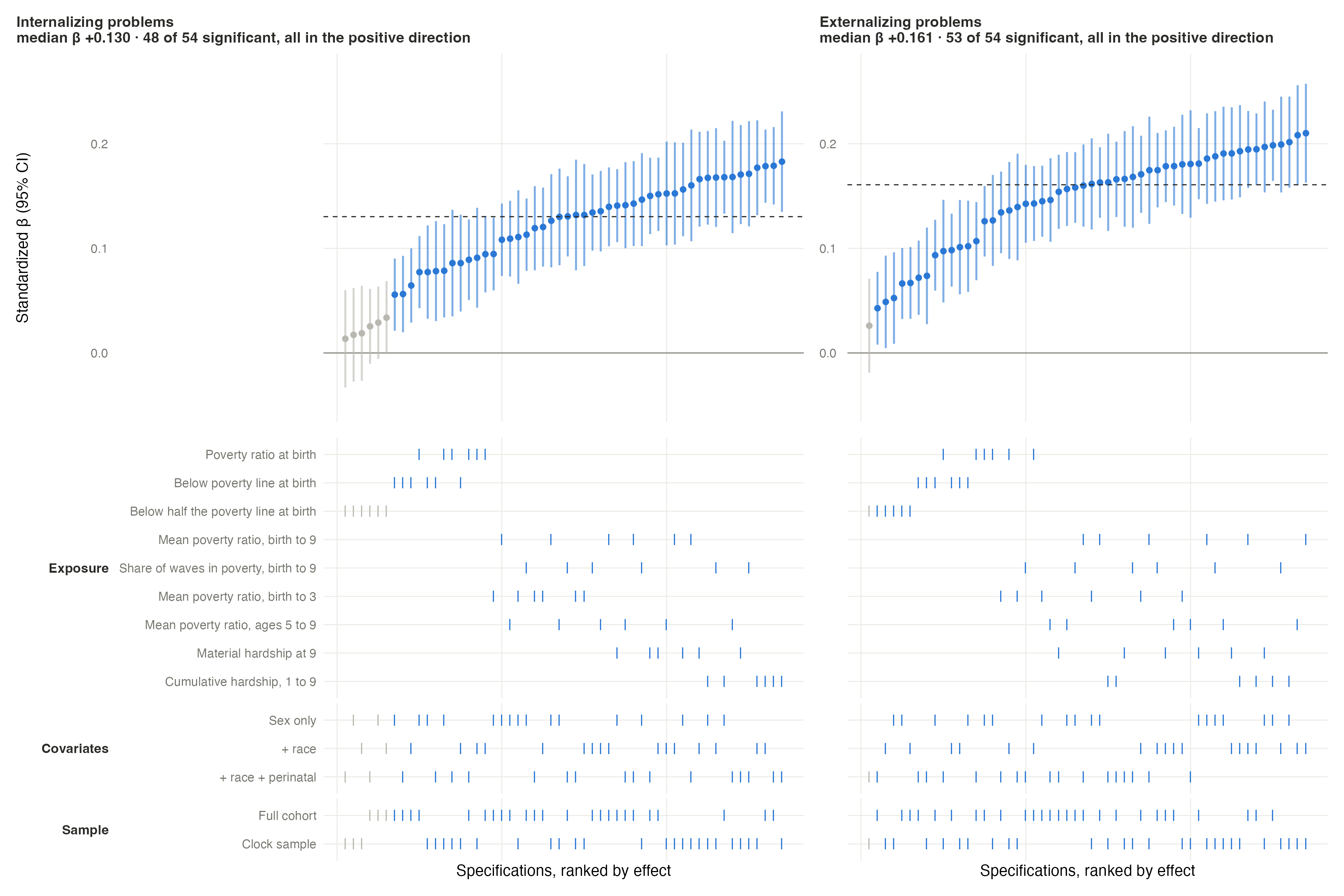

Specification curves for the association of early-life poverty and material hardship with caregiver-reported internalizing and externalizing problems (CBCL/6-18) at age 9. This is a check of the exposure measures, not part of the primary analysis. Each outcome has 54 specifications: 9 exposures × 3 covariate sets (sex; sex and race and ethnicity; sex, race and ethnicity, maternal age, prenatal smoking and low birth weight) × 2 samples (the full cohort with CBCL data, and the children with an epigenetic clock). Top, standardized β (CBCL SD per SD of exposure) with 95% CIs, ranked by estimate; blue, P < .05 in the positive direction; gray, not significant; dashed line, median. Bottom, the analytic choices for each specification. n per specification: full cohort, 2,818 to 3,293; clock sample, 1,720 to 1,977. CBCL, Child Behavior Checklist.

**Fig. S10. Early-life poverty and adolescent behavior problems at age 15.**

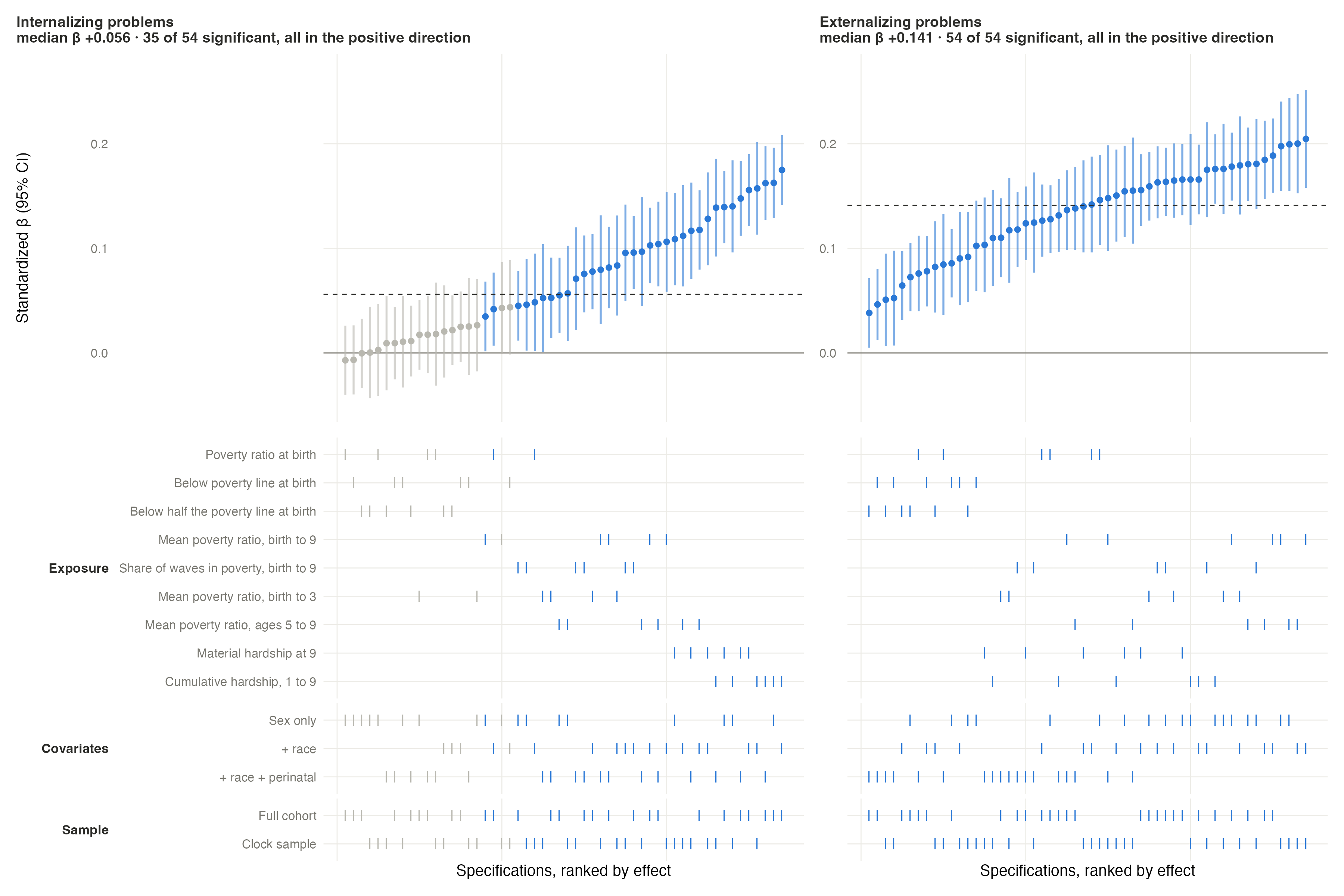

Specification curves for the association of early-life poverty and material hardship with caregiver-reported internalizing and externalizing problems (CBCL short form) at age 15. This is a check of the exposure measures, not part of the primary analysis. Each outcome has 54 specifications: 9 exposures × 3 covariate sets (sex; sex and race and ethnicity; sex, race and ethnicity, maternal age, prenatal smoking and low birth weight) × 2 samples (the full cohort with CBCL data, and the children with an epigenetic clock). Top, standardized β (CBCL SD per SD of exposure) with 95% CIs, ranked by estimate; blue, P < .05 in the positive direction; gray, not significant; dashed line, median. Bottom, the analytic choices for each specification. n per specification: full cohort, 2,874 to 3,576; clock sample, 1,785 to 2,035. CBCL, Child Behavior Checklist.

### **AI use statement**

Claude (Anthropic), using the Claude Opus 5.5 model, was used as a coding assistant to write and revise the R code that draws the supplementary figures (and the Python code for the participant flow diagram and for assembling this file). The authors specified each figure, checked the plotted values against the analysis output, and reviewed and ran all code. Claude was also used to edit the wording of the Supplementary Methods. The authors take full responsibility for the content.

### **SI References**

[1] J. A. Heiss, A. C. Just, Improved filtering of DNA methylation microarray data by detection p values and its impact on downstream analyses. Clin. Epigenetics 11, 15 (2019).

[2] L. Niu, Z. Xu, J. A. Taylor, RCP: A novel probe design bias correction method for Illumina Methylation BeadChip. Bioinformatics 32, 2659–2663 (2016).

[3] Z. Xu, L. Niu, L. Li, J. A. Taylor, ENmix: A novel background correction method for Illumina HumanMethylation450 BeadChip. Nucleic Acids Res. 44, e20 (2016).

[4] D. Freedman, D. Lane, A nonstochastic interpretation of reported significance levels. J. Bus. Econ. Stat. 1, 292–298 (1983).

[5] A. M. Winkler, G. R. Ridgway, M. A. Webster, S. M. Smith, T. E. Nichols, Permutation inference for the general linear model. Neuroimage 92, 381–397 (2014).

[6] J. G. MacKinnon, H. White, Some heteroskedasticity-consistent covariance matrix estimators with improved finite sample properties. J. Econom. 29, 305–325 (1985).

[7] T. M. Achenbach, L. A. Rescorla, Manual for the ASEBA School-Age Forms & Profiles (University of Vermont, Research Center for Children, Youth, & Families, Burlington, VT, 2001).

[8] A. T. Higgins-Chen et al., A computational solution for bolstering reliability of epigenetic clocks: Implications for clinical trials and longitudinal tracking. Nat. Aging 2, 644–661 (2022).
